# Genetic Analysis of the X Chromosome and Parkinson’s Disease Across European Populations

**DOI:** 10.64898/2026.12.14.26370491

**Authors:** The Global Parkinson’s Genetics Program (GP2), Nicole Kuznetsov

**Affiliations:** National Institute on Aging

## Abstract

**Introduction:** Sex chromosomes remain largely underexplored in Parkinson’s disease (PD) due to challenges posed by specialized quality control (QC) and imputation requirements. Only one prior PD GWAS of the X chromosome has identified genome-wide significant loci, emphasizing the need for validation in large datasets.

**Methods:** We systematically evaluated X-chromosome-specific QC and preprocessing strategies to optimize genotype imputation and accurately prepare data for a Genome-wide Association Study (GWAS). Analyses included samples from the Global Parkinson’s Genetics Program (GP2) and the Fox Insight Genetics Study (FIGS), totaling 137,774 European samples (43,159 cases; 94,615 controls) and 5,030 Ashkenazi Jewish samples (2,664 cases; 2,366 controls). We used sex- and region-specific preparation, including removal of invalid male heterozygous calls, harmonization of pseudoautosomal boundaries, and sex- and region-specific imputation. We performed both sex-stratified and sex-combined association studies per ancestry.

**Results:** We replicated previously reported sex-combined associations at the *RPL10* gene-dense region and *GPM6B* locus, with the latter achieving genome-wide significance in sex-stratified analyses for the first time. We additionally identified both sex-stratified and sex-combined genome-wide significant associations at the *RTL9* locus, providing stronger statistical evidence for this previously suggestive signal. Furthermore, we nominate six novel loci across the X chromosome, including a pseudoautosomal association at the *DHRSX* locus.

**Conclusions:** This study evaluated the impact of preprocessing steps to determine important considerations for proper QC, imputation, and GWAS of the X chromosome. Additionally, our association analysis both confirmed and expanded the set of X-linked loci implicated in PD. Therefore, this demonstrates the feasibility and importance of including the X chromosome in future genetic studies of the disease.

## INTRODUCTION

Men are roughly 2 times more likely to develop Parkinson’s disease (PD) than women in European populations, suggesting that X-linked genetic factors may contribute to disease susceptibility, either directly or through interactions with sex-specific biological pathways ^1,2^. Although this disparity likely reflects the combined influence of genetic, environmental, and lifestyle factors, the contribution of X-chromosomal variation remains understudied, with most genetic research focused predominantly on autosomes.

The X chromosome presents analytical challenges that have historically limited its inclusion in case-control genome-wide association studies (GWAS) ^3^. These challenges include dosage compensation through X-chromosome inactivation and the need for specialized handling of genotype coding, quality control (QC), and imputation, particularly in hemizygous male regions. Consequently, only a small number of PD studies have incorporated the X chromosome, and no widely adopted pipeline exists for X-chromosome analysis in large PD datasets, although previous studies have suggested approaches for proper data handling ^4-6^. The first PD X-chromosome GWAS, published in 2021, identified genome-wide significant associations (< 5E-8) in the *GPM6B* and *RPL10* regions ^7^, but replication in independent, well-powered cohorts is needed to validate these findings and uncover additional X-linked risk loci.

In this study, we assessed biologically informed methods for X-chromosome quality control, imputation, and GWAS, applied to samples from the Global Parkinson’s Genetics Program (GP2), the largest independent PD cohort examined to date for X-linked associations, supplemented by samples from the Fox Insight Genetics Study (FIGS). We examine the accuracy of genotype calls, implement sex- and region-specific preprocessing steps, and conduct sex-stratified and combined-sex GWAS across European and Ashkenazi Jewish (AJ) populations. Our analyses replicate previously reported loci, identify novel candidate regions in PD risk, extend genetic investigations to the pseudoautosomal region, and demonstrate the importance of incorporating the X chromosome into PD genetic studies.

## METHODS

### Study Design

We aimed to assess the impact of X-chromosome variation on Parkinson’s disease risk while systematically evaluating preprocessing steps to determine which combinations most effectively improve imputation quality across the pseudoautosomal (PAR) and non-pseudoautosomal (non-PAR) regions. Genotype and phenotype data were obtained from the Global Parkinson’s Genetics Program (GP2 Release 12; DOI 10.5281/zenodo.20932193) and the Fox Insight Genetics Study (FIGS) ^8^. All GP2 participants were genotyped using the Illumina NeuroBooster Array v1.0, which provides enhanced coverage of genomic regions relevant to neurological diseases, including 79,994 sex-chromosomal variants. We performed genotype clustering for sex-chromosomal variants separately from autosomal variants, as previously described ^9^. FIGS participants were previously genotyped using the Illumina Global Screening Array, a comparable genotyping platform. However, because the FIGS array provided insufficient variant coverage within PAR, we restricted analyses of this region to GP2 samples only.

Comprehensive sample- and variant-level quality control was performed on raw genotype data from both cohorts using the GenoTools pipeline ^10^ and standard GP2 release-wide QC procedures. This included removing duplicate samples and excluding individuals related beyond the second-degree threshold, as determined by kinship inference using KING ^11^, implemented within the pipeline. Globally-inferred, autosomal ancestry predictions performed by GenoTools identified individuals of genetically-defined European ancestry, including a subset of AJ participants, who comprised the primary analytic populations for this study. Given the elevated population structure observed on the X chromosome, which reflects its reduced effective population size and increased sensitivity to genetic drift and local adaptation, we limited our analyses to genetically homogeneous European cohorts and analyzed AJ samples separately to better control for ancestry-related confounding ^7, 12^.

We genetically inferred sex during the GenoTools QC process using X-chromosome homozygosity estimates (F-statistics) and comparisons to clinically recorded sex. Individuals with ambiguous genetic sex classifications (intermediate F-statistics between 0.25 and 0.75) or discordance between genetically inferred and recorded sex were excluded from downstream analyses.

We collected phenotypic information for GP2 participants following ethical approval and written informed consent at each contributing site. PD case status was assigned by neurologists according to the United Kingdom Parkinson’s Disease Society Brain Bank criteria, with the exception that the criterion restricting the number of affected relatives was not applied ^13^. Control participants underwent neurological evaluation and were excluded if evidence of neurodegenerative disease was observed. To supplement with FIGS samples, we combined PD cases from FIGS, including a subset of participants from the 23andMe PD cohort, with population controls from the National Cancer Institute (NCI) ^14, 15^. NCI participants were classified as population controls if they had no reported neurological disease and were not taking medications for PD.

Consequently, the two datasets represented distinct frameworks: GP2 comprised clinically characterized PD cases and neurologically evaluated controls, while the combined FIGS-NCI dataset included PD cases and population-based controls, more closely resembling a biobank-style study design. Figure 1 illustrates the study design, which incorporated separate male-only, female-only, and combined-sex groups. For the combined-sex analyses, we jointly analyzed male and female samples within each chromosomal region before association testing, rather than meta-analyzing them separately, to maximize statistical power. Meta-analysis was reserved for integrating results across independent studies and ancestries.

**Figure 1.**
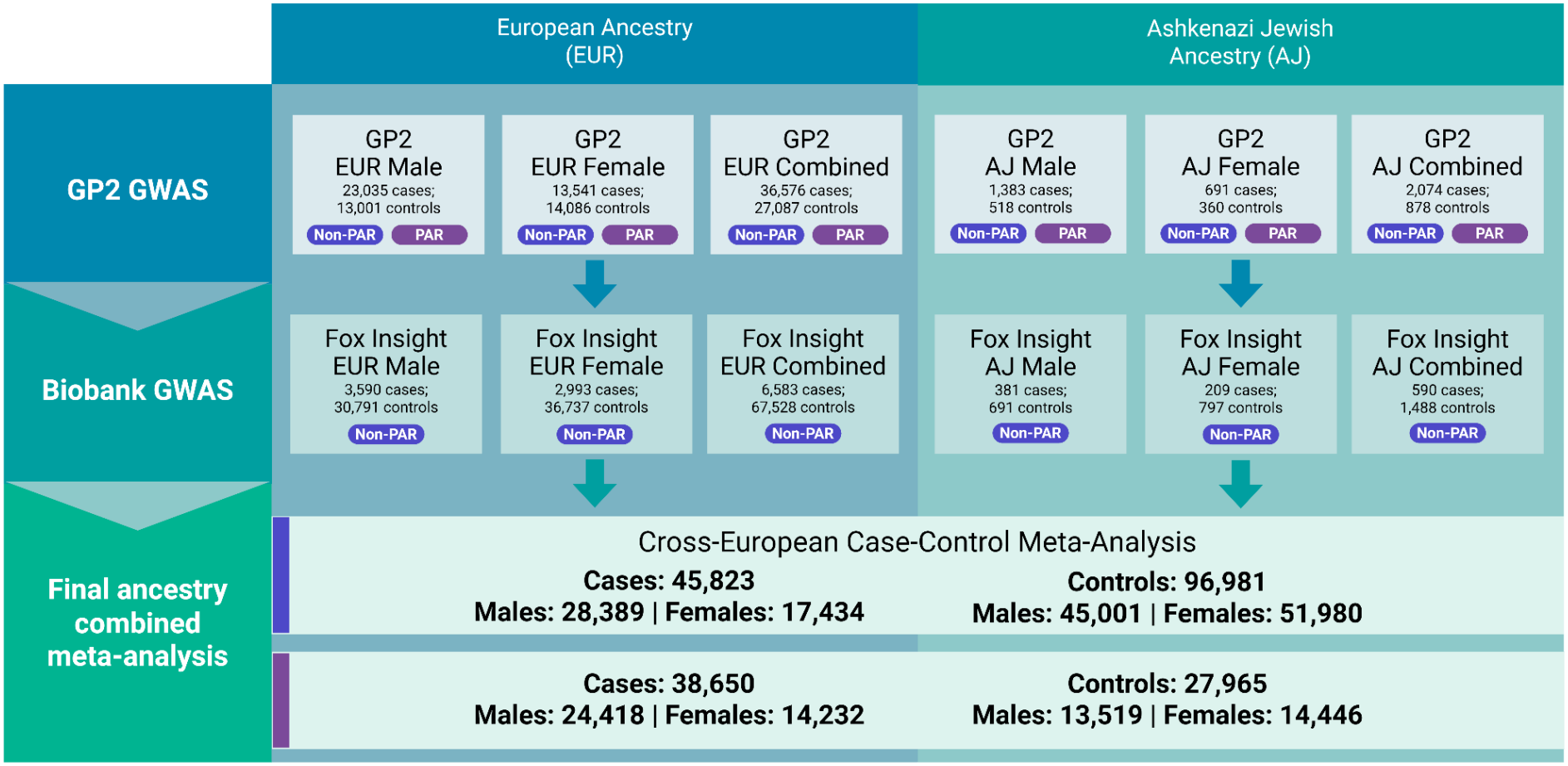
Flowchart detailing study design schema and sample counts. Study design and sample size for each ancestry and dataset. “Combined” datasets represent the merger of male and female samples, rather than a meta-analysis of the sexes.

### Chromosome-Specific Quality Control

Following GenoTools pre-processing, additional X-chromosome-specific considerations were required to ensure biologically accurate downstream analyses. PAR and non-PAR regions have distinct inheritance patterns and therefore require separate handling. Notably, males are hemizygous for the non-PAR region and cannot exhibit diploid genotypes in these intervals. We therefore needed to prevent imputation from reintroducing diploid calls into cleaned male non-PAR data.

To address these sex-specific biological constraints, we processed male and female samples separately within each genetically defined ancestry group. Supplementary Figure 1 outlines the workflow applied to each cohort, incorporating sex-chromosome-specific quality control before imputation to ensure accurate outputs. Heterozygous genotypes in the male non-PAR region were set to missing, and PAR boundaries were matched to the TOPMed-r3 reference panel (GRCh38: PAR1 < 2,781,479 bp; non-PAR 2,781,479-155,701,383 bp; PAR2 > 155,701,383 bp)^16^.

We performed imputation separately for male non-PAR and PAR regions within each ancestry. This enabled TOPMed’s built-in Ploidy and Mixed Genotypes Check to work properly (https://topmedimpute.readthedocs.io/en/latest/pipeline/#chromosome-x-pipeline). We converted the resulting imputed variants to PLINK2 ^17^ formats for association analyses. Because male non-PAR loci should not contain dosage-based diploid representations, we ensured that this region was converted without dosage flags during PLINK2’s VCF to PGEN conversion. All commands used for pre- and post-imputation processing in this analysis are available at: https://github.com/GP2code/GP2_EUR_XWAS.

### Chromosome-Specific GWAS

We performed GWAS using PLINK2 within each genetically inferred ancestry group for male-only, female-only, and combined-sex cohorts. We also performed analyses separately for the non-PAR and PAR regions. We controlled for population structure using autosomal principal components (PCs), with combined analyses adjusted using PCs derived from the full cohort and sex-stratified analyses adjusted using PCs calculated within each sex. We selected the number of PCs as covariates based on scree-plot inspection, retaining components that cumulatively explained at least 90% of the variance. In European populations, prior work has shown no substantive differences in association results when adjusting for autosomal versus X-chromosome-specific PCs ^18^. We included genetically determined sex as an additional covariate in the combined-sex models.

Given the unique biology of the X chromosome, association testing was performed using an X-chromosome inactivation model (via the --xchr-model 2 flag in PLINK2). Consistent with the approach described by Le Guen et al.^7^, we applied a random X-inactivation model in which male genotypes are coded as 0/2 and female genotypes as 0/1/2. This coding scheme reflects dosage compensation through random X-chromosome inactivation, whereby each X chromosome in females has an equal probability of being silenced ^19,20^.

We defined genome-wide significant independent loci using a significance threshold of P < 5E-8, and identified lead SNPs (Single Nucleotide Polymorphisms) using GWASlab ^21^ within 150 kb windows. Genomic inflation for the chromosome was evaluated on variants with a minor allele frequency (MAF) ≥ 1% in each analysis using λ and λ_1000_ ^22^ to reduce potential bias from rare variants. We performed conditional analysis using GCTA-COJO (Genome-wide Complex Trait Analysis, v1.94.1) under default settings to identify additional independent signals at each locus, as described elsewhere ^23, 24^.

We conducted meta-analyses across cohorts and ancestry groups using METAL ^25^, applying a heterogeneity filter of I^2^ < 80% to limit associations with substantial between-group heterogeneity. For meta-analyses combining GP2 and FIGS, we required at least three contributing cohort-ancestry groups to ensure representation from both cohorts, whereas GP2-only meta-analyses required at least two groups to ensure representation from both European and AJ ancestries. We evaluated both fixed-effect and random-effects models, using the DerSimonian-Laird estimator for the latter. Loci that achieved genome-wide significance under the fixed-effect model but not the random-effects model were considered potentially heterogeneous across populations, warranting further investigation of ancestry- or cohort-specific effects and their generalizability. We generated forest plots to visualize effect estimates and assess the contributions of individual ancestry groups and cohorts to the overall association signals (Supplementary Figures 2-12).

**Figure 2.**
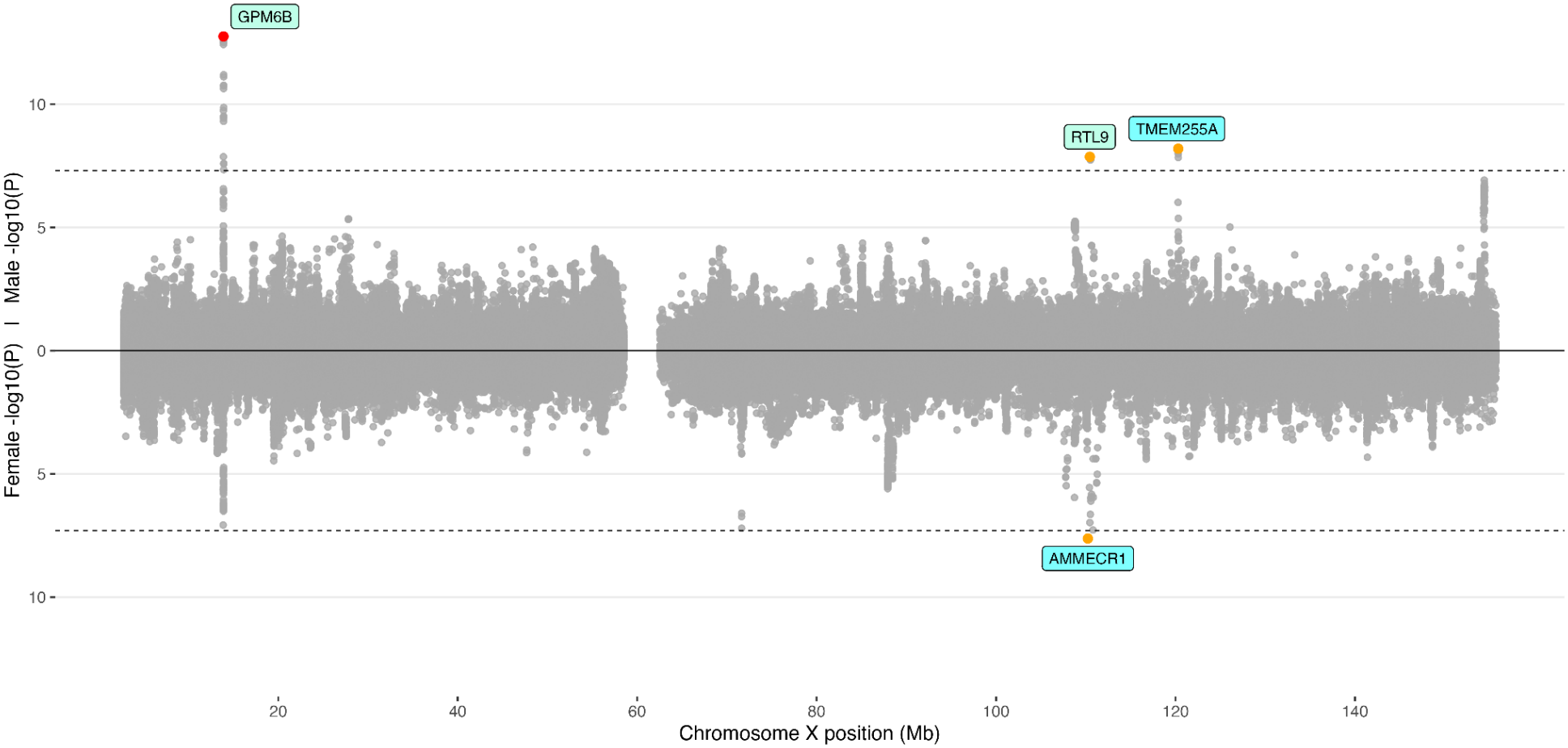
Miami Plot for Sex-Stratified Meta-analyses. The nearest gene is labeled for each genome-wide significant locus (3 male-stratified, 1 female-stratified). Variant points are color-coded with orange indicating significance levels between P < 5×10^−8^ and P = 5×10^−9^, while red indicates variants with P < 5×10^−9^.

Finally, to test whether any variant’s effect on PD risk differed between males and females, we compared sex-stratified effect size estimates using a two-sample Z-test. Variants were matched between the male and female analyses on chromosome, position, and alleles, with female estimates oriented to the male effect allele. P-values were Bonferroni-corrected for the number of variants tested.

## RESULTS

### Impact of Chromosome-Specific QC Steps

To evaluate the quality of raw genotype clustering generated by Illumina’s GenTrain 3 algorithm (https://www.illumina.com/content/dam/illumina/gcs/assembled-assets/marketing-literature/gentrain-tech-note-m-gl-01258/gentrain-tech-note-m-gl-01258.pdf) and to ensure that our dataset was suitable for sex-stratified X-chromosome analyses, we assessed concordance of heterozygous genotype calls between whole-genome sequencing (WGS) and NBA genotypes. We evaluated concordance in 1,000 samples at overlapping X-chromosome variants across sexes and genomic regions. As summarized in Supplementary Table 1, heterozygous genotype agreement exceeded 98% in regions with WGS joint calls. Incorrect heterozygous genotypes in male non-PAR NBA data, our primary concern for X-chromosome GWAS, represented only 32% of discordant calls and around 0.44% of all calls (Supplementary Table 1a).

**Table 1.** X-Chromosome QC Steps. Multiple preprocessing pipelines were tested on Ashkenazi Jewish (AJ) male samples to generate clean, analysis-ready genotype files. The table summarizes the sequential quality control and file handling performed before and after imputation with TOPMed to prevent the propagation of invalid male genotypes across samples. Data processing and filtering steps were implemented using PLINK2.

| **Quality Control Steps** | **Method 1** | **Method 2** | **Method 3** | **Method 4** | **Method 5** |
|---|---|---|---|---|---|
| Impute males and females separately | ✓ | ✓ | ✓ | ✓ | ✓ |
| Set invalid male heterozygous calls in non-PAR region to missing |  | ✓ | ✓ | ✓ | ✓ |
| Ensure PAR regions overlap with TOPMed position ranges |  |  | ✓ | ✓ | ✓ |
| Impute PAR and non-PAR separately for males |  |  | ✓ |  | ✓ |
| Convert VCF outputs to PLINK2 files without dosages | ✓ | ✓ |  | ✓ | ✓ |
| **Remaining Problematic Variants Post-Imputation** | **1,123,687** | **1,019,550** | **119,335** | **8,818** | **0** |

After GenoTools preprocessing, we further quantified the persistence of problematic heterozygous calls in imputed datasets. Using a test set of 2,146 AJ male samples, we evaluated how many residual diploid calls remained in the non-PAR region after imputation. Table 1 summarizes the number of remaining invalid diploid calls under different combinations of pre- and post-imputation quality control procedures. These comparisons indicated that Method 5 most effectively eliminated biologically implausible heterozygous genotypes in males, and thus represents the appropriate chromosome-specific preprocessing strategy for our GWAS pipeline. Preprocessing yielded clean hemizygous inputs for TOPMed, with hemizygous genotype structure preserved following imputation.

### Summary of Non-PAR GWAS Findings

We included 142,804 participants with individual-level genotype and clinical data in our European and AJ association analyses, comprising 45,823 Parkinson’s disease cases (28,389 males; 17,434 females) and 96,981 controls (45,001 males; 51,980 females). We present sex-stratified meta-analysis results across GP2 and FIGS in a Miami plot (Figure 2). We observed association signals at the *GPM6B* locus in both sexes, with a genome-wide significant association in males (rs16999087; P = 1.78E-13) and a near-genome-wide significant association in females (rs5934133; P = 8.44E-08). The lead variants differed between sexes and showed limited linkage disequilibrium (D′ = 0.469, R^2^ = 0.152; https://ldlink.nih.gov/ldpair).

Additional peaks are identified in nearby genes around 110Mb, with males reaching genome-wide significance in *RTL9* and females in *AMMECR1*. We identified another genome-wide significant association at the *TMEM255A* locus in males, with no comparable signal in females. Additional suggestive associations were detected exclusively in males near 154 Mb, overlapping the *DNASE1L1, TAFAZZIN*, and *RPL10* genes (P = 1.20E-07), and only in females near 71 Mb at the *BX276092*.*7* locus (P = 6.22E-08).

Table 2 summarizes the genome-wide significant lead SNPs identified across all meta-analyses. LocusZoom plots of the local architecture surrounding each lead variant are featured in Supplementary Figures 13-21. All but one lead variant achieved a mean estimated imputation accuracy (R^2^) or empirical imputation accuracy (ER^2^) score around 0.9 or above across contributing cohorts. For the remaining variant, FIGS primarily drove the lower mean imputation accuracy, which was reduced in both European (R^2^ = 0.726 and 0.732 in males and females, respectively) and AJ groups (R^2^ = 0.247 and 0.401, respectively). In contrast, GP2 demonstrated consistently high imputation accuracy for the same variant across European (R^2^ = 0.934 and 0.937 in males and females, respectively) and AJ ancestry groups (R^2^ = 0.913 and 0.944, respectively).

**Table 2.** Non-PAR Genome-wide significant lead SNPs by meta-analysis. Nominated variants within each locus reached genome-wide significance (< 5 × 10^−8^) in meta-analyzed samples across their respective sex-combined or sex-stratified analysis of the non-pseudoautosomal (non-PAR) region. Reported statistics include the effect allele (EA), effect allele frequency (EAF), effect size (BETA), standard error of the effect estimate (SE), association P value, Estimated Imputation Accuracy Score (R^2^) or Empirical Imputation Accuracy Score (ER^2^) for the separate male and female imputations variants that were imputed or typed, respectively.The “+” symbol accompanying *RPL10* denotes a gene-dense region, with *RPL10* selected as the representative gene to maintain consistency with previous literature.

| **SOURCE** | **SEX** | **rsID** | **SNPID** | **NEAREST GENE** | **EA** | **EAF** | **BETA** | **SE** | **P** | **P(R)** | **I<sup>2</sup>** | **N** | **Male (E)R<sup>2</sup>** | **Female (E)R<sup>2</sup>** |
|---|---|---|---|---|---|---|---|---|---|---|---|---|---|---|
| GP2<br>+<br>FIGS<br>Meta-Analysis | COMBINED | rs16999087 | X:13897124:T:C | *GPM6B* | C | 0.175 | 0.089 | 0.010 | 9.27E-19 | 6.17E-10 | 21.5 | 142764 | 1.000 | 1.000 |
|  |  | rs28830934 | X:108818934:A:T | *RNU6-309P* | T | 0.059 | -0.095 | 0.016 | 6.48E-09 | 8.40E-07 | 7.9 | 142753 | 0.963 | 0.959 |
|  |  | rs41306249 | X:110454215:T:C | *RTL9* | C | 0.042 | 0.149 | 0.020 | 4.11E-14 | 4.11E-14 | 0.0 | 142787 | 0.925 | 0.896 |
|  |  | rs5909697 | X:120302612:G:A | *TMEM255A* | A | 0.139 | 0.069 | 0.011 | 6.45E-10 | 4.00E-06 | 17.6 | 142781 | 0.990 | 0.990 |
|  |  | rs8689 | X:154436152:A:G | *RPL10+* | G | 0.104 | 0.069 | 0.013 | 3.81E-08 | 3.81E-08 | 0.0 | 142363 | 0.924 | 0.922 |
|  | MALE | rs16999087 | X:13897124:T:C | *GPM6B* | C | 0.178 | 0.088 | 0.012 | 1.78E-13 | 1.45E-04 | 40.0 | 73390 | 0.975 | 0.970 |
|  |  | rs41306249 | X:110454215:T:C | *RTL9* | C | 0.043 | 0.133 | 0.023 | 1.36E-08 | 1.36E-08 | 0.0 | 73390 | 0.925 | 0.896 |
|  |  | rs5909697 | X:120302612:G:A | *TMEM255A* | A | 0.140 | 0.077 | 0.013 | 6.40E-09 | 6.40E-09 | 0.0 | 73390 | 0.990 | 0.990 |
|  | FEMALE | rs62595768 | X:110228046:G:A | *AMMECR1* | A | 0.035 | 0.221 | 0.040 | 2.39E-08 | 2.39E-08 | 0.0 | 69414 | 0.705 | 0.754 |
| GP2 Only Meta-Analysis | COMBINED | rs16999087 | X:13897124:T:C | *GPM6B* | C | 0.178 | 0.098 | 0.012 | 3.47E-16 | 2.31E-07 | 12.6 | 66575 | 1.000 | 1.000 |
|  |  | rs73459702 | X:19707642:G:T | *SH3KBP1* | T | 0.135 | -0.072 | 0.013 | 3.91E-08 | 3.91E-08 | 0.0 | 66548 | 0.993 | 0.993 |
|  |  | rs41306249 | X:110454215:T:C | *RTL9* | C | 0.047 | 0.134 | 0.022 | 1.81E-09 | 1.81E-09 | 0.0 | 66598 | 0.925 | 0.896 |
|  |  | rs5909697 | X:120302612:G:A | *TMEM255A* | A | 0.139 | 0.083 | 0.013 | 5.03E-10 | 5.03E-10 | 0.0 | 66592 | 0.995 | 0.995 |
|  | MALE | rs16999087 | X:13897124:T:C | *GPM6B* | C | 0.182 | 0.098 | 0.014 | 5.20E-12 | 5.35E-03 | 33.4 | 37937 | 1.000 | 1.000 |
|  |  | rs5909697 | X:120302612:G:A | *TMEM255A* | A | 0.140 | 0.089 | 0.016 | 2.20E-08 | 2.20E-08 | 0.0 | 37937 | 0.995 | 0.995 |

Comparison of the combined-sex and male-only significant association results identified three overlapping gene regions with concordant lead variants (Supplementary Figures 13-15). The suggestive association in the male-only analysis overlapped the *RPL10* gene-dense region, a locus which reached genome-wide significance in the combined-sex analysis (Supplementary Figure 16). LocusCompare plots comparing male and female association signals at all lead loci are presented in Supplementary Figures 22-30, with detailed effect estimates for all genome-wide significant associations provided in Supplementary Table 2. No variants reached statistical significance in the effect-size comparisons between male-only and female-only results, providing no evidence of sex-specific heterogeneity in genetic effects.

The combined-sex GP2-FIGS meta-analysis identified an additional novel locus beyond those detected in the sex-stratified results. This locus, *RNU6-309P*, exhibited a suggestive association in the GP2-only meta-analysis (P = 1.29E-07) but reached genome-wide significance following the inclusion of FIGS (P = 6.48E-09), with the same lead variant identified in both analyses. Conversely, the GP2-only meta-analysis identified an additional association at the *SH3KBP1* locus that did not reach even suggestive significance in the combined GP2-FIGS meta-analysis. Further examination of this locus (Supplementary Figure 30) indicates that the association signal was primarily driven by GP2 European samples, with the inclusion of FIGS weakening the overall association.

Supplementary Tables 3-8 present all lead and sub-threshold variants that may represent emerging or biologically relevant signals in our meta-analyses and the contributing European and AJ sex-specific and combined analyses. Scaled genomic inflation factors are reported in Supplementary Table 9, demonstrating nominal λ_1000_ values at or below 1.02 across all meta-analyses.

### Replication of Previous Findings

The loci at *GPM6B* and *RTL9* identified in both the sex-combined and sex-specific meta-analyses across GP2 and FIGS have been reported previously by Le Guen et al.^7^, although only nominated in their sex-combined analyses. While the *RTL9* locus did not achieve genome-wide significance in their independent replication datasets, our findings demonstrated strong concordance in effect size and direction with their meta-analysis results. The strongest signal at the *RTL9* lead variant (rs41306249) yielded BETA = 0.149 (SE = 0.020; P = 4.1E-14), closely aligning with the estimate reported by Le Guen et al.^7^ for the same variant (BETA = 0.140; SE = 0.029; P = 9.8E-8).

Le Guen et al.^7^ also highlighted a second genome-wide significant locus within a gene-dense region, identifying *RPL10* as a gene of interest. We also observed an association peak at this locus in the combined-sex results of our GP2-FIGS meta-analysis in Figure 3, although in a different lead SNP (rs8689). However, our effect estimates at their nominated variant rs28602900 (BETA = 0.064; SE = 0.012; P = 1.3E-07) were consistent with their results (BETA = 0.095; SE = 0.019; P = 1.8E-08) and directionally aligned with other prior findings, such as a meta-analysis of Latin American cohorts ^6^ (BETA = 0.344; SE = 0.146; P = 0.017). Supplementary Table 10 provides a comprehensive comparison of all loci nominated in Le Guen et al.^7^ with the GP2-FIGS meta-analysis results.

**Figure 3.**
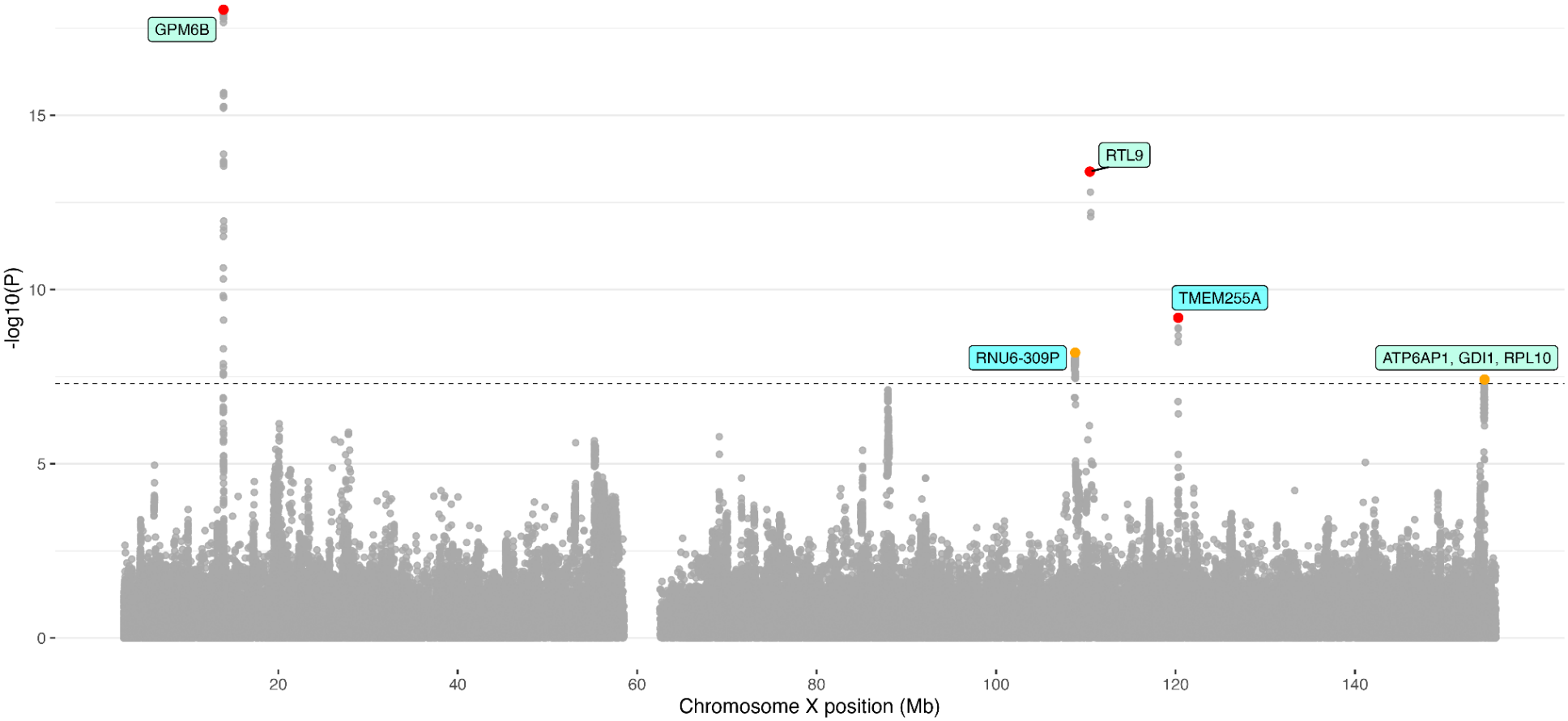
Manhattan Plot for Combined-Sex Meta Analysis. The nearest gene to each of the 5 significant loci is labeled in green for previously-identified loci and in blue for novel loci. Variant points are color-coded with orange indicating significance levels between P < 5×10^−8^ and P = 5×10^−9^, while red indicates variants with P < 5×10^−9^.

### Summary of PAR GWAS Findings

Association analyses of the PAR region were restricted to GP2 participants across European and AJ ancestries, comprising 66,615 individuals, including 38,650 Parkinson’s disease (PD) cases (24,418 males and 14,232 females) and 27,965 controls (13,519 males and 14,446 females). The combined-sex analysis identified a genome-wide significant association within PAR1 at the *DHRSX* locus, with supporting evidence for this gene from the male-only analysis (P = 5.64E-08) and a suggestive association in females (P = 6.00E-06). Different lead variants were nominated across all combined-sex and sex-stratified analyses in this locus. Sex-combined lead variants are highlighted in Table 3 with their respective sex-stratified signals featured in Supplementary Table 11. Sex-stratified signals across PAR1 and PAR2 are illustrated in the Miami plot in Supplementary Figure 31 but did not reach genome-wide significance.

**Table 3.** PAR Genome-wide significant lead SNPs by meta-analysis. Nominated variants within each locus reached genome-wide significance (< 5 × 10^−8^) in meta-analyzed samples across their respective sex-combined or sex-stratified analysis of the pseudoautosomal (PAR) region. Reported statistics include the effect allele (EA), effect allele frequency (EAF), effect size (BETA), standard error of the effect estimate (SE), association P value, Estimated Imputation Accuracy Score (R^2^) or Empirical Imputation Accuracy Score (ER^2^) for the separate male and female imputations variants that were imputed or typed, respectively.

| **SOURCE** | **SEX** | **rsID** | **SNPID** | **NEAREST GENE** | **EA** | **EAF** | **BETA** | **SE** | **P** | **P(R)** | **I<sup>2</sup>** | **N** | **Male (E)R<sup>2</sup>** | **Female (E)R<sup>2</sup>** |
|---|---|---|---|---|---|---|---|---|---|---|---|---|---|---|
| GP2 Only Meta-Analysis | COMBINED | rs181771311 | XY:2211565:A:G | *DHRSX* | G | 0.708 | -0.092 | 0.014 | 9.74E-12 | 2.30E-02 | 72.8 | 59237 | 0.904 | 0.933 |
|  |  | rs35860415 | XY:2763290:G:A | *XG* | A | 0.029 | -0.207 | 0.037 | 3.02E-08 | 3.02E-08 | 0.0 | 53832 | 0.623 | 0.718 |

Although regional association results at the *DHRSX* locus revealed multiple peaks (Figure 4), conditional and joint (COJO) analysis was performed to determine whether these signals represented statistically independent associations. Following conditioning on the lead variant rs181771311, no additional variants within the *DHRSX* region retained genome-wide significance, suggesting that the observed peaks were largely attributable to a single underlying association signal. These findings support rs181771311 as the primary lead variant at the *DHRSX* locus; however, the COJO analysis identified only one additional independent signal near *XG*, which remained at the threshold of genome-wide significance following conditional analysis (unconditional P = 3.02E-08, conditional P = 5.00e-08), suggesting a potentially distinct association warranting further investigation. Although the full *XG* locus (GRCh38 2,752,040-2,816,500) extends into the non-PAR region, the lead variant (rs35860415) is located within PAR1, near the border of the region.

**Figure 4.**
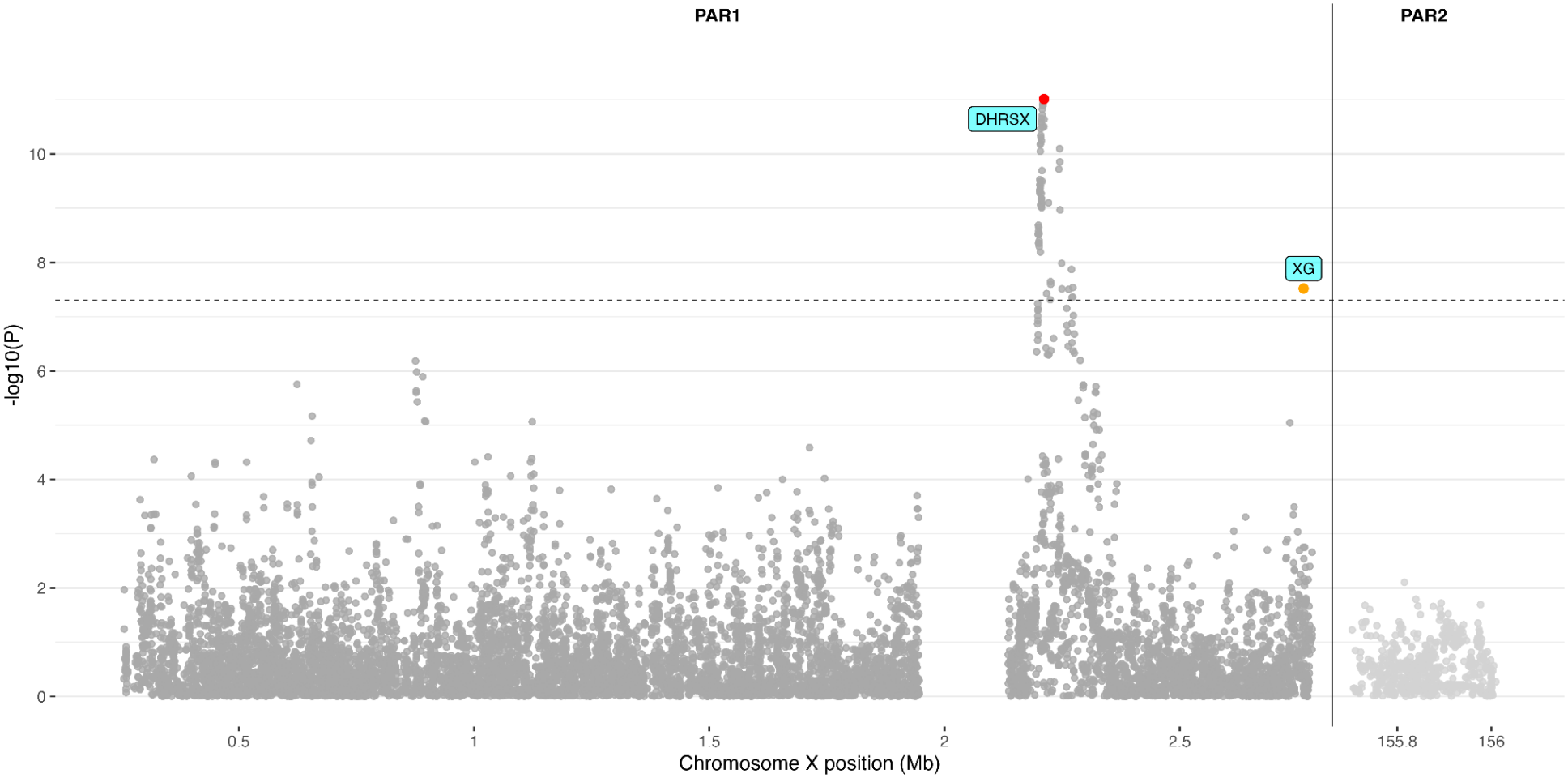
Manhattan Plot. The nearest gene to each of the 2 significant PAR1 loci is labeled in blue for novel loci. Variant points are color-coded with orange indicating significance levels between P < 5×10^−8^ and P = 5×10^−9^, while red indicates variants with P < 5×10^−9^. This figure only shows PAR1 (left) and PAR2 (right) regions of the chromosome. PAR: Pseudoautosomal regions

## DISCUSSION

In this study, the largest X-chromosome GWAS of PD to date, we replicated previously reported X-linked loci and nominated several novel candidate risk loci. We confirmed associations at *GPM6B* and the *RPL10* gene-dense region, with *GPM6B* reaching genome-wide significance in a sex-stratified analysis for the first time, and provided genome-wide significant evidence for the previously suggestive *RTL9* locus. We identified six novel loci: *RNU6-309P, TMEM255A, AMMECR1*, and *SH3KBP1* in the non-PAR region, and *DHRSX* and *XG* in PAR1. To our knowledge, these are the first genome-wide significant associations with PD reported in the pseudoautosomal regions, which are routinely excluded from GWAS.

Despite stratifying by sex, which typically reduces effective sample size, our analyses retained sufficient statistical power to detect genome-wide significant associations in the previously nominated locus of *GPM6B* and the suggested locus at *RTL9*. The *RTL9* locus achieved effect estimates highly concordant with those reported by Le Guen et al.^7^, although it did not achieve genome-wide significance in their independent datasets. This same lead variant (rs41306249) has previously been implicated in sex-specific genetic regulation of testosterone levels ^26^, further suggesting a broader biological relevance of *RTL9* that may extend to PD risk.

Our analyses additionally nominated novel loci at *RNU6-309P, TMEM255A, AMMECR1*, and *SH3KBP1*. Although the roles of these genes in PD pathogenesis have not been fully characterized, *TMEM255A* has been featured in previous investigations exploring shared biological pathways between gliomas and PD, as well as differential gene expression in Alzheimer’s disease (AD) and PD ^27, 28^. Similarly, proteomic analyses identified *SH3KBP1* as an adaptor protein that interacts with a myosin motor protein upregulated in microglia associated with neurodegeneration. This interaction network also included an established AD risk gene, suggesting a potential role for *SH3KBP1*-associated pathways in neurodegenerative pathology ^29^. However, the *SH3KBP1* association only reached genome-wide significance in our GP2-specific meta-analysis, warranting cautious interpretation and independent replication. Collectively, these findings provide preliminary biological context for the nominated loci, although further investigations are needed.

Notably, our analyses extended beyond the non-PAR region and identified genome-wide significant associations in the PAR loci *DHRSX* and *XG*, with signals not previously reported in PD GWAS. *DHRSX* is linked to regulation of autophagy, which can play a role in pathologies such as neurodegeneration when affected by stress factors ^30,31^. This locus has also been implicated in brain imaging-derived phenotypes and imaging genetics as well as being upregulated in males with ischemic stroke ^32–34^. The *XG* gene encodes the Xg blood group antigen, a relatively understudied blood group system that has been explored for its associations with markers of unhealthy aging in the UK Biobank ^35^. *XG* also spans the boundary between PAR1 and the X-specific region, where previous research has shown pronounced differences in allele frequencies between X and Y chromosomes and sexes. These findings may reflect reduced recombination where our lead *XG* variant is located near this boundary ^36^.

Further characterization of PAR1 variation and sex-dependent effects, such as differences in tissue-specific gene expression and variability in escape from X-chromosome inactivation, may provide insight into the biological mechanisms underlying these novel associations with PD risk ^37^.

### Limitations

This study has several limitations inherent to its design and the population analyzed. First, our analyses were restricted to variants that are well represented in current imputation reference panels, which constrained our ability to investigate rare X-chromosome variants that may also contribute to PD risk. Similarly, differences in genotyping array coverage between cohorts constrained our investigation of the PAR region. In addition, we focused primarily on individuals of European ancestry, which limits the generalizability of our findings and emphasizes the need for more studies in diverse populations to better characterize X-linked genetic risk across ancestries.

Several analytical challenges also warrant consideration. Although we employed a random X-chromosome inactivation model, alternative models, such as escape from inactivation or skewed inactivation, may capture additional biological complexity and should be explored in future work. Second, the analysis and interpretation of associations within the PAR regions remain technically challenging, as commonly used genomic visualization and annotation tools do not consistently account for sequences shared between the X and Y chromosomes. These limitations, which may vary depending on the reference genome and underlying annotation framework, necessitated customized downstream analyses and may complicate the interpretation and replication of PAR-associated signals.

## Conclusions

Overall, this study provides a systematic evaluation of preprocessing steps specifically for running X-chromosome GWAS in large-scale datasets. By validating and expanding the catalog of X-linked loci implicated in PD risk as well as guiding methodological considerations for X-chromosome analyses, our study contributes to the growing recognition of sex-chromosome biology in the study of neurodegenerative disease.

## Data Availability

Data used in the preparation of this article were obtained from GP2. Specifically, we used Tier 2 data from GP2 release 12 (DOI 10.5281/zenodo.20932193). Tier 1 data can be accessed by completing a form on the Accelerating Medicines Partnership in Parkinson's Disease (AMP-PD) website (https://amp-pd.org/register-for-amp-pd). Tier 2 data access requires approval and a Data Use Agreement signed by your institution. Fox Insight data can be accessed at (https://foxinsight.michaeljfox.org/register). All code generated for this article, and the identifiers for all software programs and packages used, are available on GitHub (https://github.com/GP2code/GP2_EUR_XWAS) and were given a persistent identifier via Zenodo (DOI 10.5281/zenodo.24763710).

## ACKNOWLEDGEMENTS

This project was supported as part of the Global Parkinson’s Genetics Program (GP2) (https://gp2.org), a research program of Aligning Science Across Parkinson’s (ASAP) (https://ror.org/03zj4c476). ASAP is managed by the Coalition for Aligning Science (CAS) (https://ror.org/00rf4ez40). The Michael J. Fox Foundation for Parkinson’s Research (MJFF) (https://ror.org/03arq3225) is the funding and strategic partner. For a complete list of GP2 members see https://doi.org/10.5281/zenodo.7904831.

This research was supported by the Aligning Science Across Parkinson’s Initiative, the Intramural Research Program, National Institute on Aging, National Institutes of Health, Department of Health and Human Services, project ZO1 AG000949, and the Michael J. Fox Foundation for Parkinson’s Research. This work utilized the computational resources of the NIH STRIDES Initiative (https://cloud.nih.gov) through the Other Transaction agreement - Azure: OT2OD032100, Google Cloud Platform: OT2OD027060, Amazon Web Services: OT2OD027852. This work utilized the computational resources of the NIH HPC Biowulf cluster (https://hpc.nih.gov).

## DATA AND CODE AVAILABILITY

Data used in the preparation of this article were obtained from GP2. Specifically, we used Tier 2 data from GP2 release 12 (DOI 10.5281/zenodo.20932193). Tier 1 data can be accessed by completing a form on the Accelerating Medicines Partnership in Parkinson’s Disease (AMP®-PD) website (https://amp-pd.org/register-for-amp-pd). Tier 2 data access requires approval and a Data Use Agreement signed by your institution. Fox Insight data can be accessed at (https://foxinsight.michaeljfox.org/register). All code generated for this article, and the identifiers for all software programs and packages used, are available on GitHub (https://github.com/GP2code/GP2_EUR_XWAS) and were given a persistent identifier via Zenodo (DOI 10.5281/zenodo.24763710).

## CONTRIBUTIONS

Nicole Kuznetsov, Hampton L. Leonard, Mary B. Makarious, Kristin Levine, and Dan Vitale designed the analysis, analyzed the data, and drafted the initial manuscript.

Kristin Levine, Hampton L. Leonard, Mary B. Makarious, Dan Vitale, Mat Koretsky, and Nicole Kuznetsov contributed to quality control of GP2 genetic data and making it available to researchers.

Cornelis Blauwendraat and Andrew B. Singleton led study design, data logistics, and funding of the study.

Huw Morris, Manuela Tan, Hirotaka Iwaki, Ellie Stafford, Lietsel Jones, Shannon Ballard, and Claire Wegel (Complex and Compliance Working Groups) designed the GP2 complex study, clinical and genetic data generation and preparation, and legal / data sharing logistics.

Laurel Screven, Kali Burke, Amanda Schneeweis, and Natalia López González del Rey managed the study and project logistics.

All other members of GP2 (contributors) contributed data and made critical revisions to this article.

