## Supplementary Figure for "Genetic Analysis of the X Chromosome and Parkinson’s Disease Across European Populations"

### SUPPLEMENTARY FIGURES

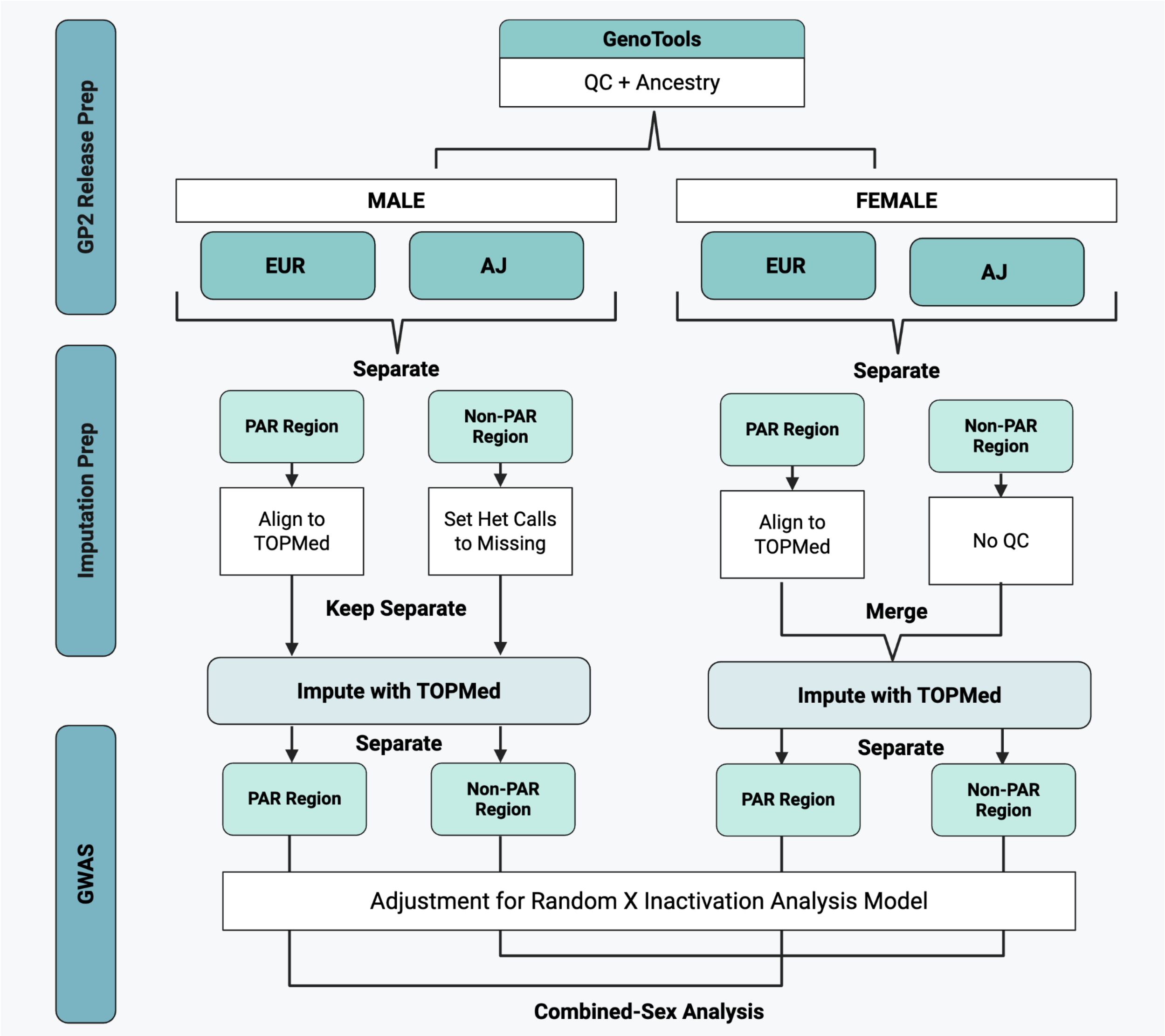



**Supplementary Figure 1. Analysis Workflow Diagram** | Overview of the analytic pipeline applied to each ancestry group to generate sex-stratified and combined-sex association results across X-chromosome regions. QC: Quality Control; EUR: European ancestry; AJ: Ashkenazi Jewish ancestry; PAR: Pseudoautosomal regions; Non-PAR: Non-pseudoautosomal regions

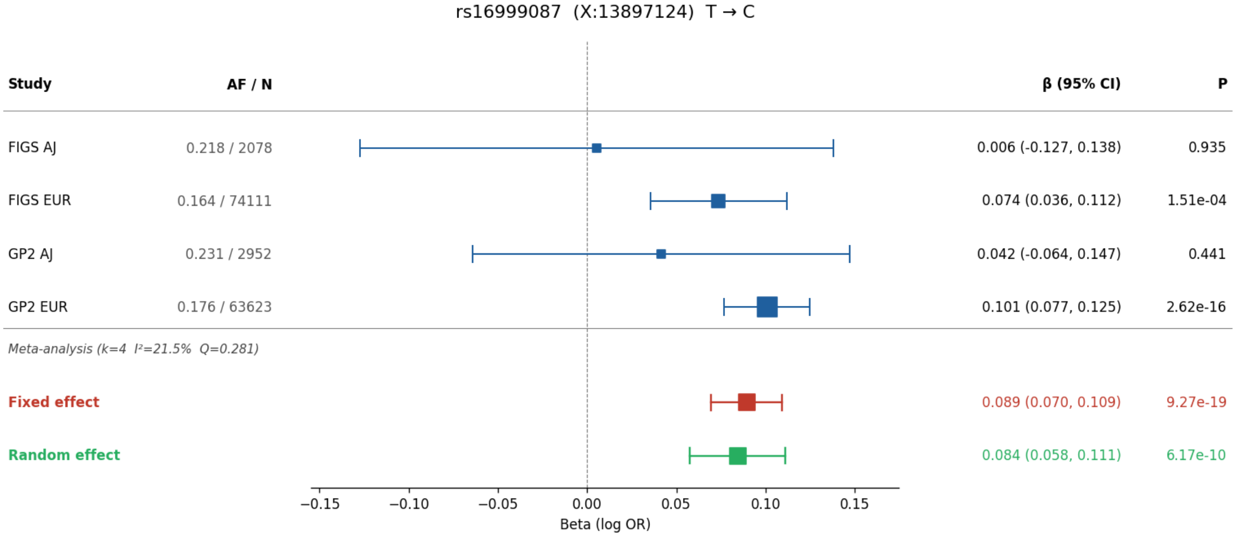


**Supplementary Figure 2. Meta-analysis Forest plot for the *GPM6B* locus (rs16999087)** | Effect estimates across studies in the combined-sex meta-analysis of FIGS and GP2 EUR and AJ ancestries. FIGS: Fox Insight Genetics Study; GP2: Global Parkinson’s Genetics Program

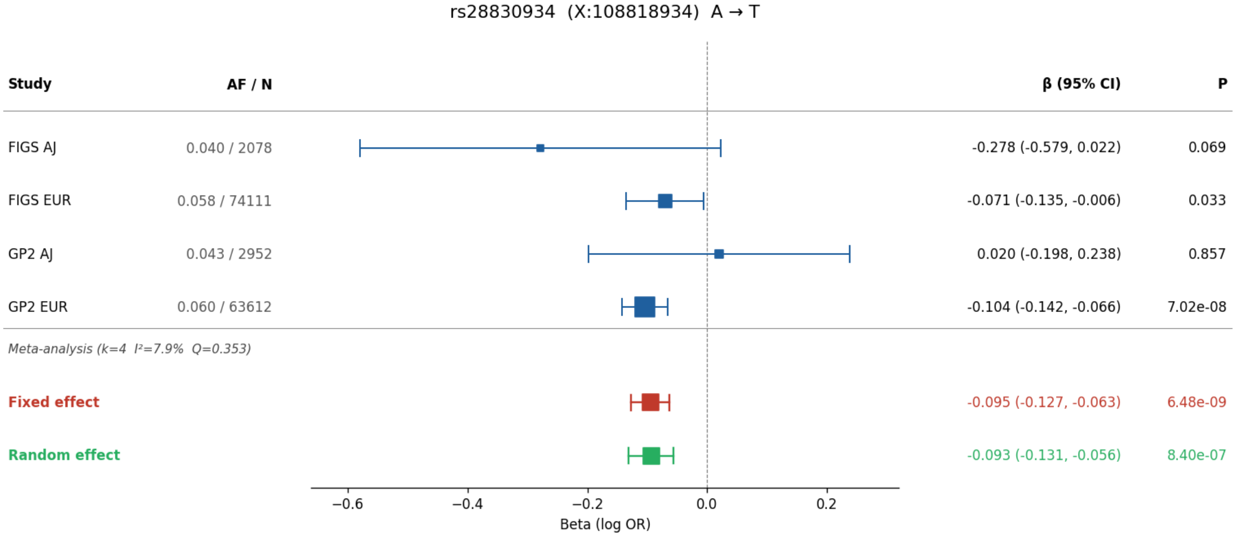


**Supplementary Figure 3. Meta-analysis Forest plot for the *RNU6-309P* locus (rs28830934)** | Effect estimates across studies in the combined-sex meta-analysis of FIGS and GP2 EUR and AJ ancestries.

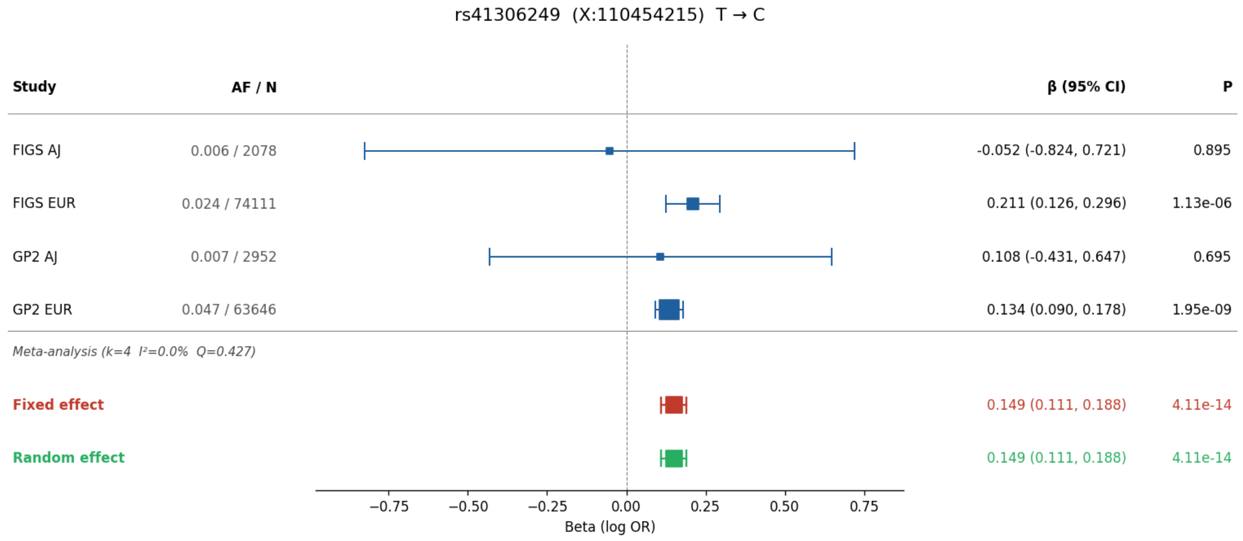


**Supplementary Figure 4. Meta-analysis Forest plot for the *RTL9* locus (rs41306249)** | Effect estimates across studies in the combined-sex meta-analysis of FIGS and GP2 EUR and AJ ancestries.

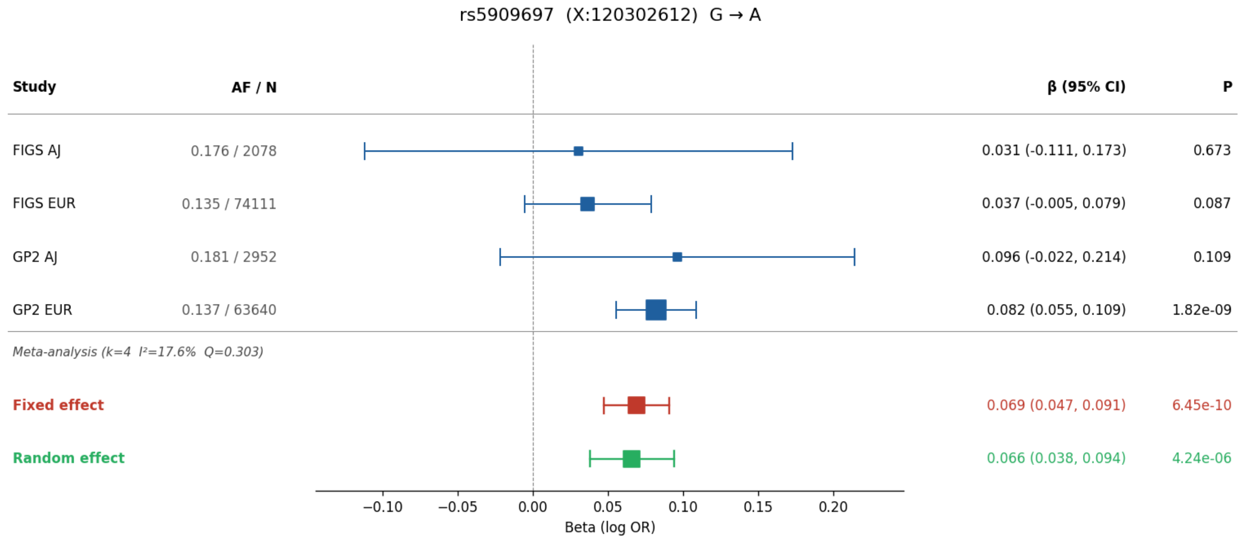


**Supplementary Figure 5. Meta-analysis Forest plot for the *TMEM255A* locus (rs5909697)** | Effect estimates across studies in the combined-sex meta-analysis of FIGS and GP2 EUR and AJ ancestries.

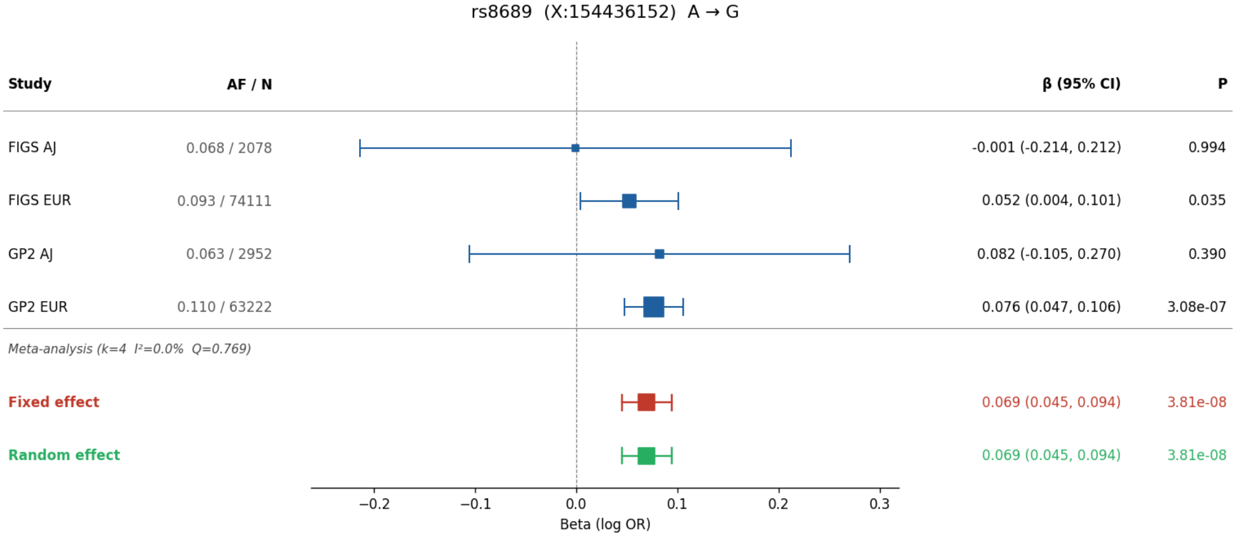


**Supplementary Figure 6. Meta-analysis Forest plot for the *ATP6AP1, GDI1, RPL10* locus (rs8689)** | Effect estimates across studies in the combined-sex meta-analysis of FIGS and GP2 EUR and AJ ancestries.

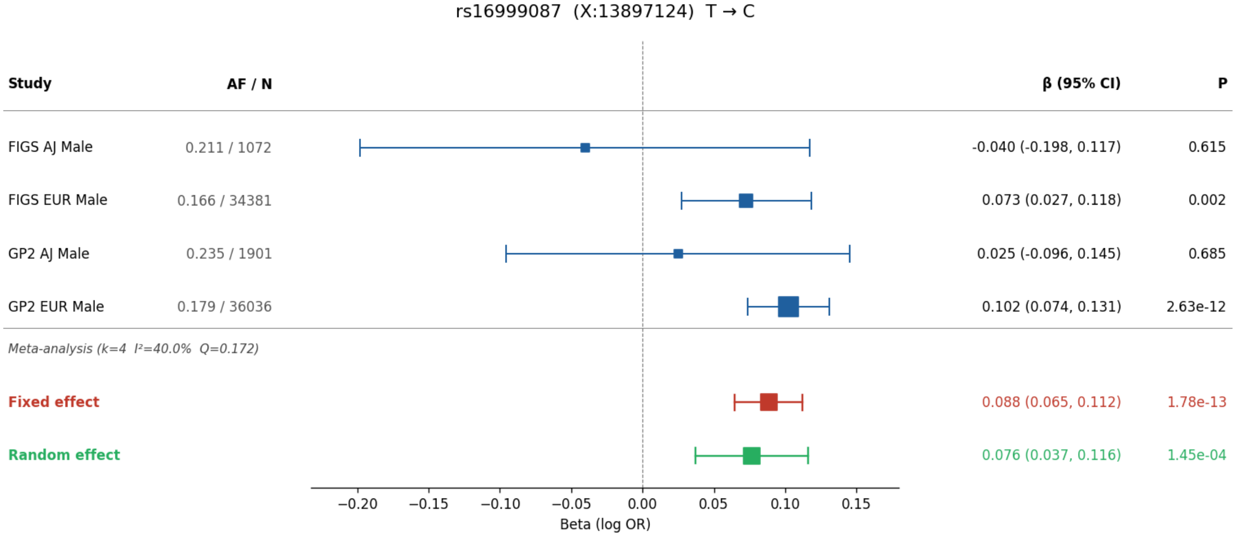


**Supplementary Figure 7. Meta-analysis Forest plot for the *GPM6B* locus (rs16999087)** | Effect estimates across studies in the male-only meta-analysis of FIGS and GP2 EUR and AJ ancestries.

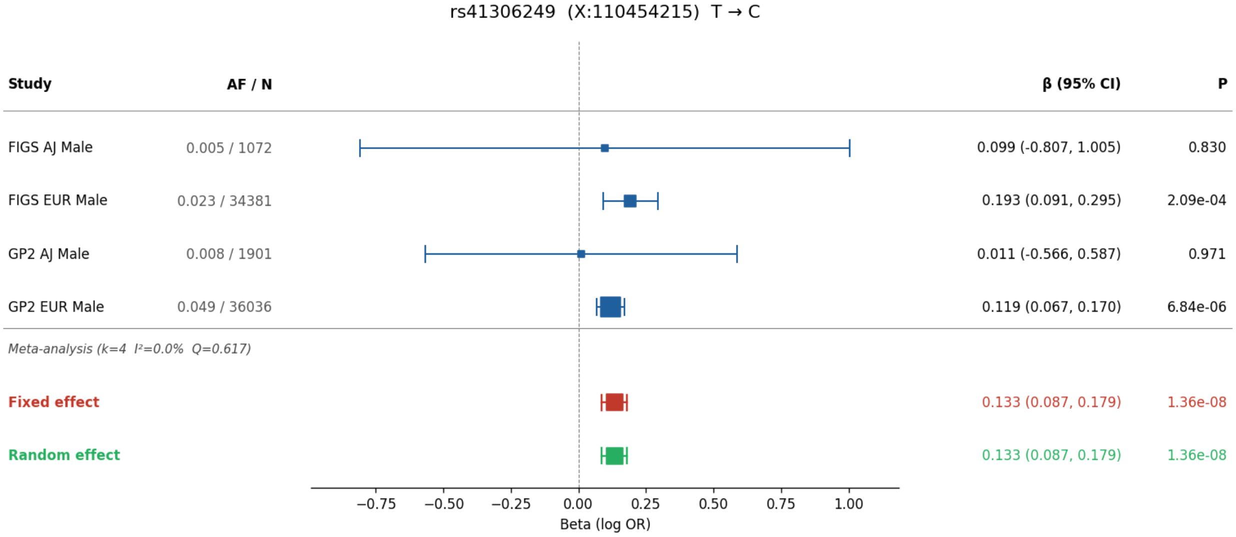


**Supplementary Figure 8. Meta-analysis Forest plot for the *RTL9* locus (rs41306249)** | Effect estimates across studies in the male-only meta-analysis of FIGS and GP2 EUR and AJ ancestries.

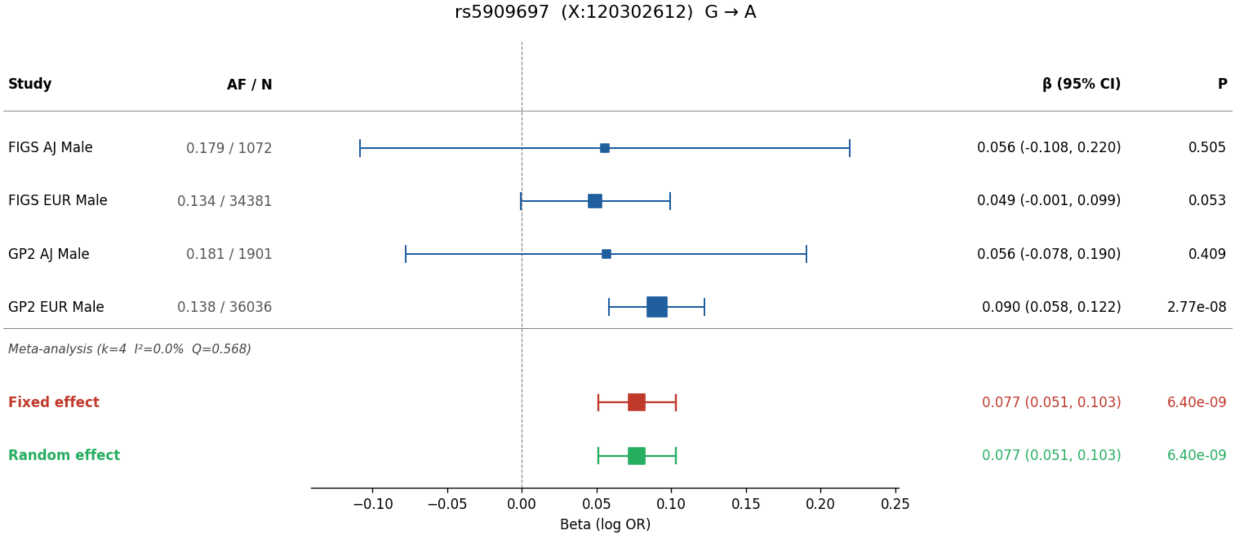


**Supplementary Figure 9. Meta-analysis Forest plot for the *TMEM255A* locus (rs5909697)** | Effect estimates across studies in the male-only meta-analysis of FIGS and GP2 EUR and AJ ancestries.

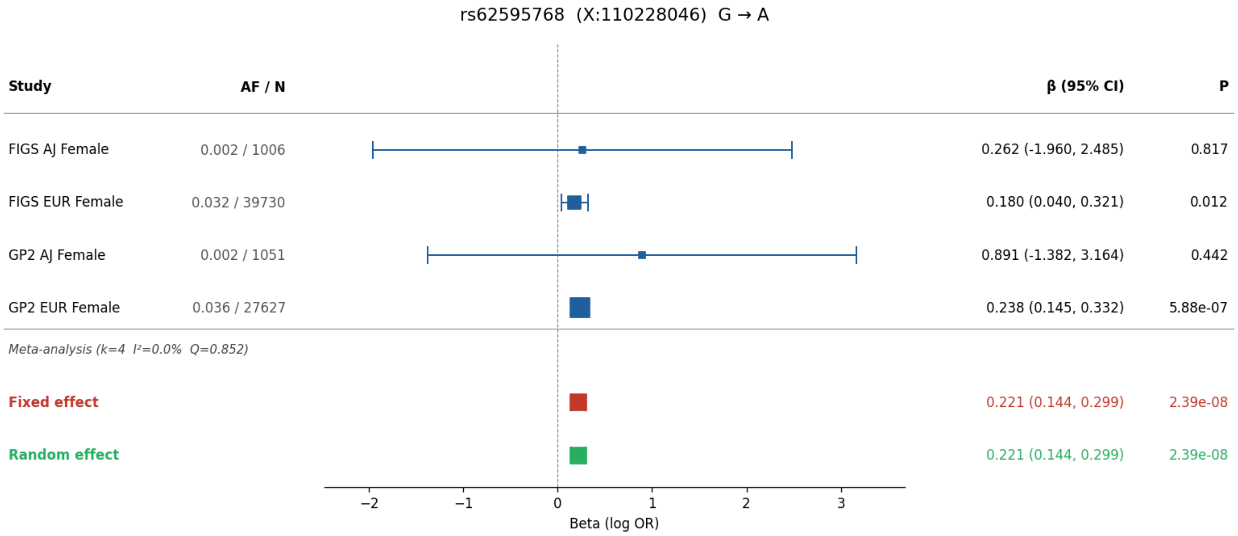



**Supplementary Figure 10. Meta-analysis Forest plot for the *AMMECR1* locus (rs62595768)** | Effect estimates across studies in the female-only meta-analysis of FIGS and GP2 EUR and AJ ancestries.

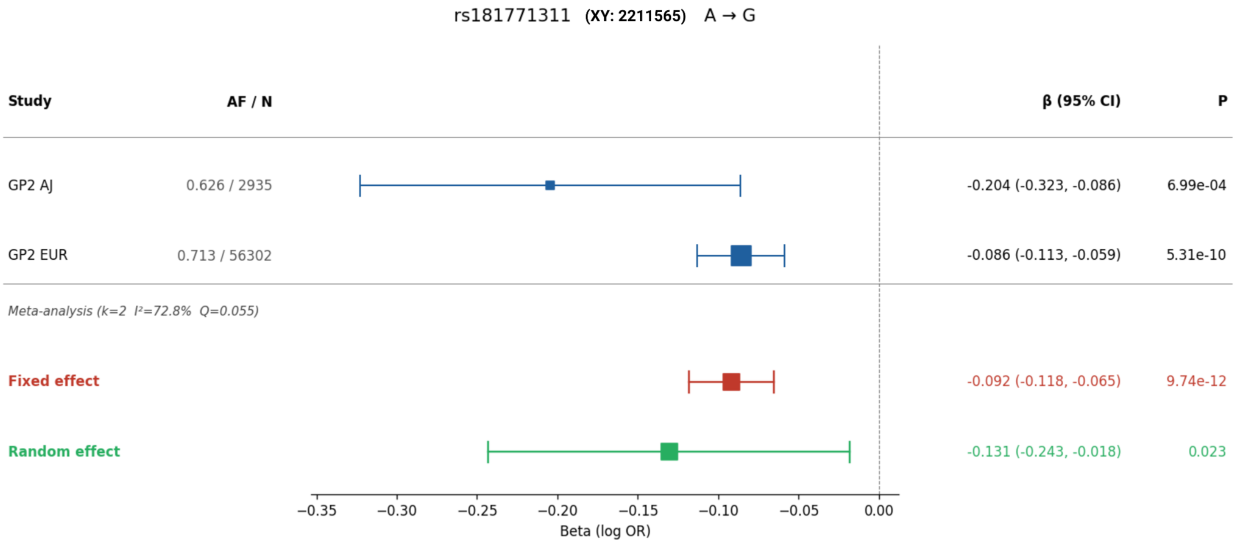



**Supplementary Figure 11. Meta-analysis Forest plot for the *DHRSX* locus (rs181771311)** | Effect estimates across the GP2 EUR and AJ ancestries in the combined-sex meta-analysis of the PAR region.

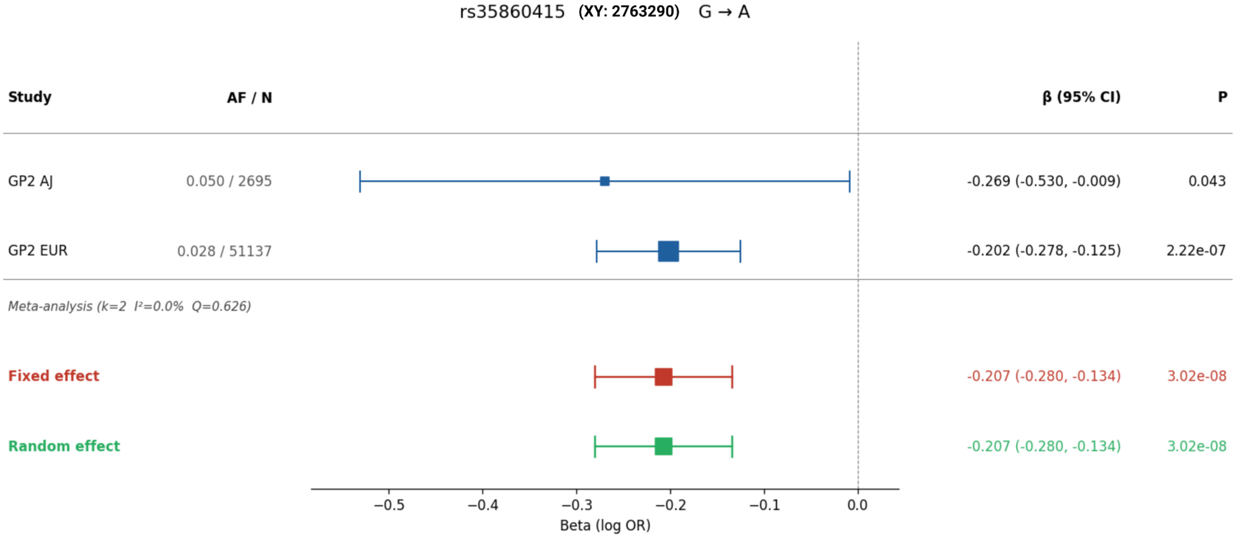


**Supplementary Figure 12. Meta-analysis Forest plot for the *XG* locus (rs35860415)** | Effect estimates across the GP2 EUR and AJ ancestries in the combined-sex meta-analysis of the PAR region.

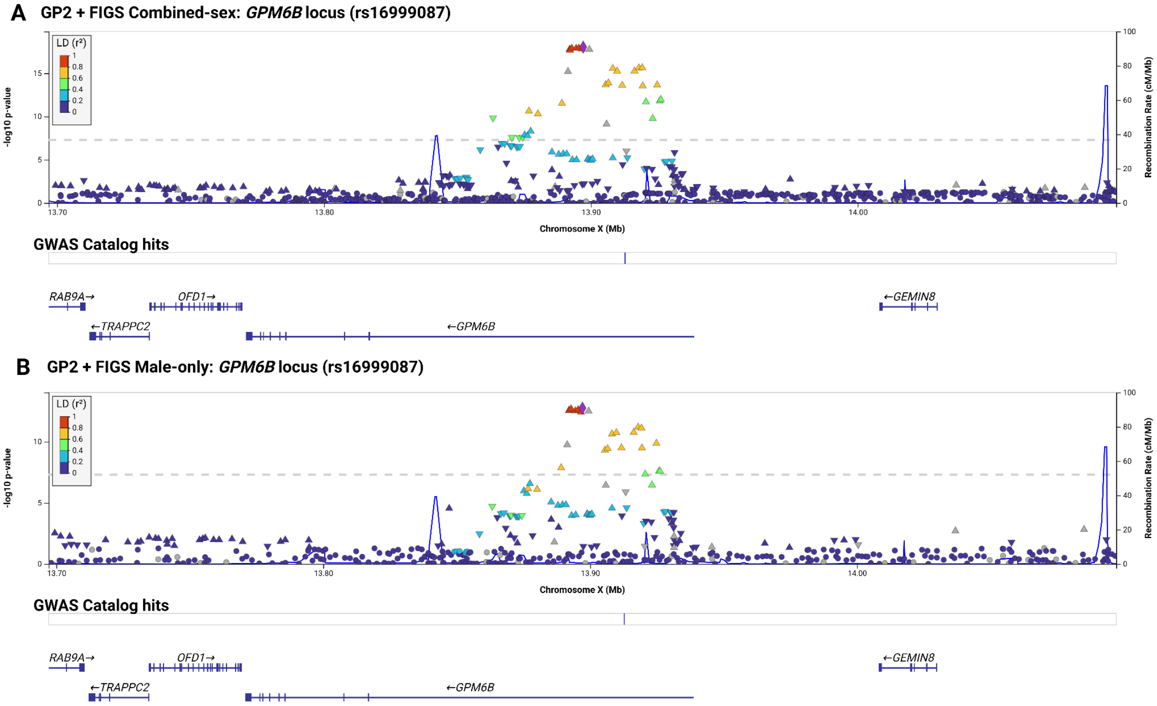


**Supplementary Figure 13. LocusZoom plot at *GPM6B* locus (rs16999087)** | Local architecture of the *GPM6B* locus at the lead variant from both A: GP2 & FIGS combined-sex meta-analysis across EUR and AJ ancestries, B: GP2 & FIGS male-only meta-analysis across EUR and AJ ancestries. LD: Linkage disequilibrium

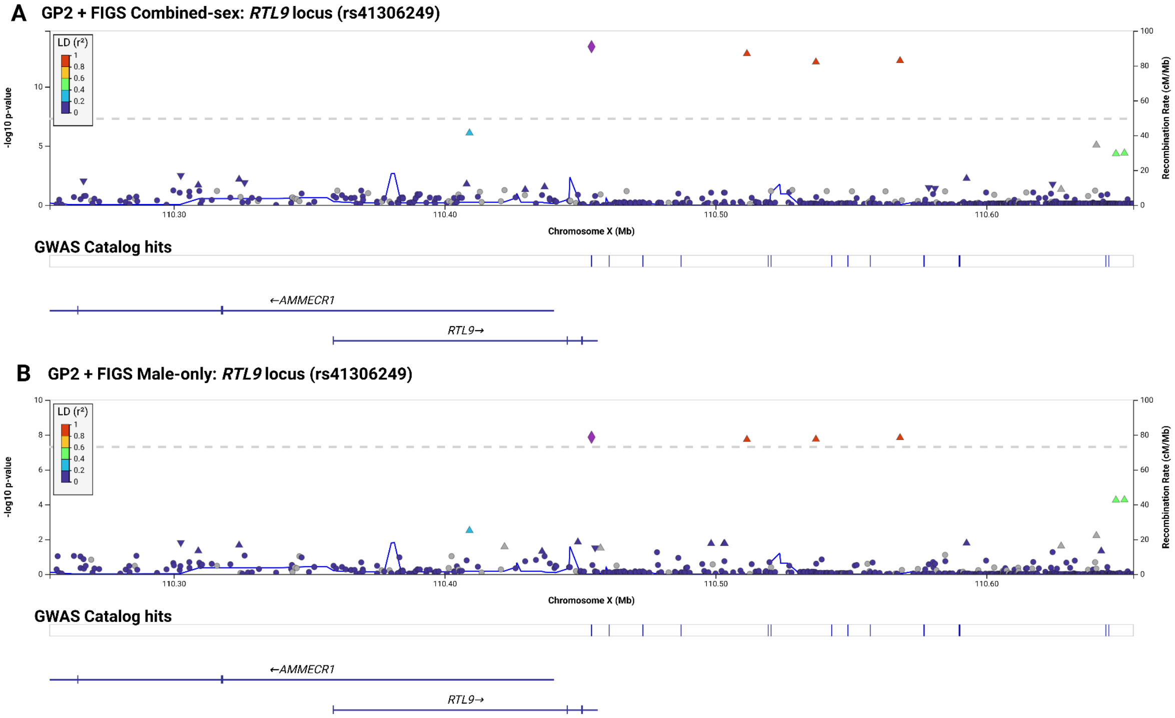


**Supplementary Figure 14. LocusZoom plot of the *RTL9* locus (rs41306249)** | Local architecture of the *RTL9* locus at the lead variant from both A: GP2 & FIGS combined-sex meta-analysis across EUR and AJ ancestries, B: GP2 & FIGS male-only meta-analysis across EUR and AJ ancestries

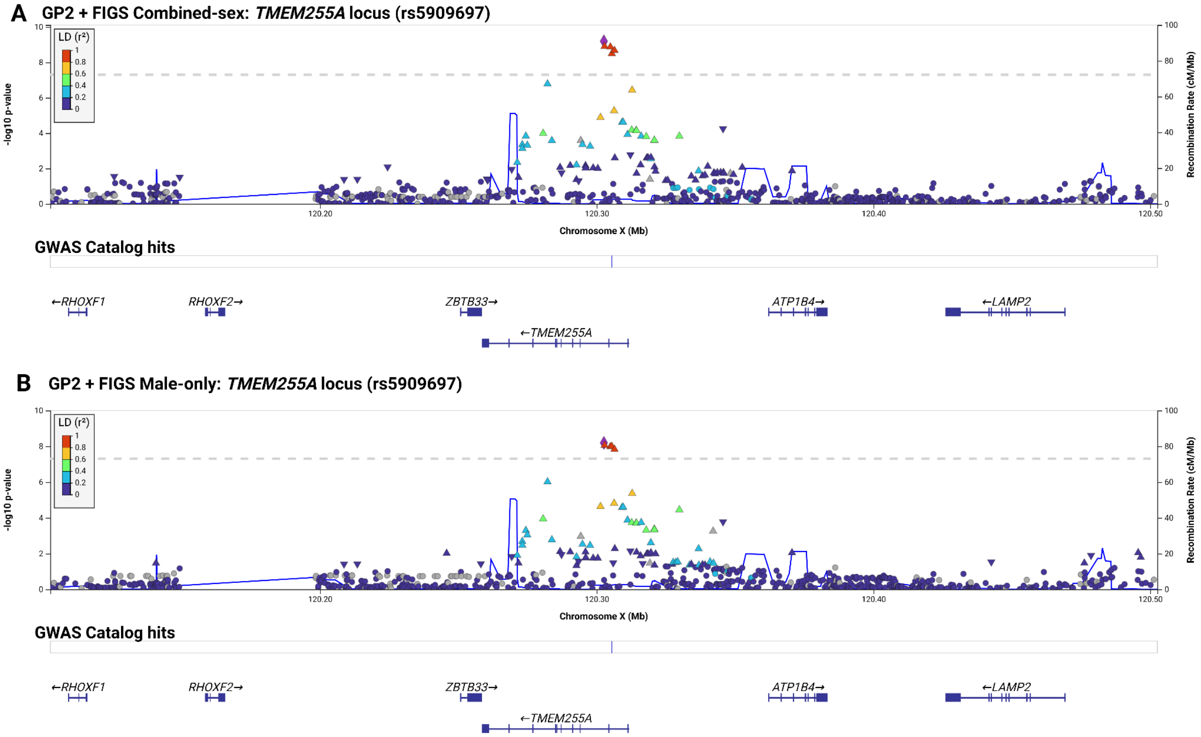


**Supplementary Figure 15. LocusZoom plot of the *TMEM255A* locus (rs5909697)** | Local architecture of the *TMEM255A* locus at the lead variant from both A: GP2 & FIGS combined-sex meta-analysis across EUR and AJ ancestries, B: GP2 & FIGS male-only meta-analysis across EUR and AJ ancestries

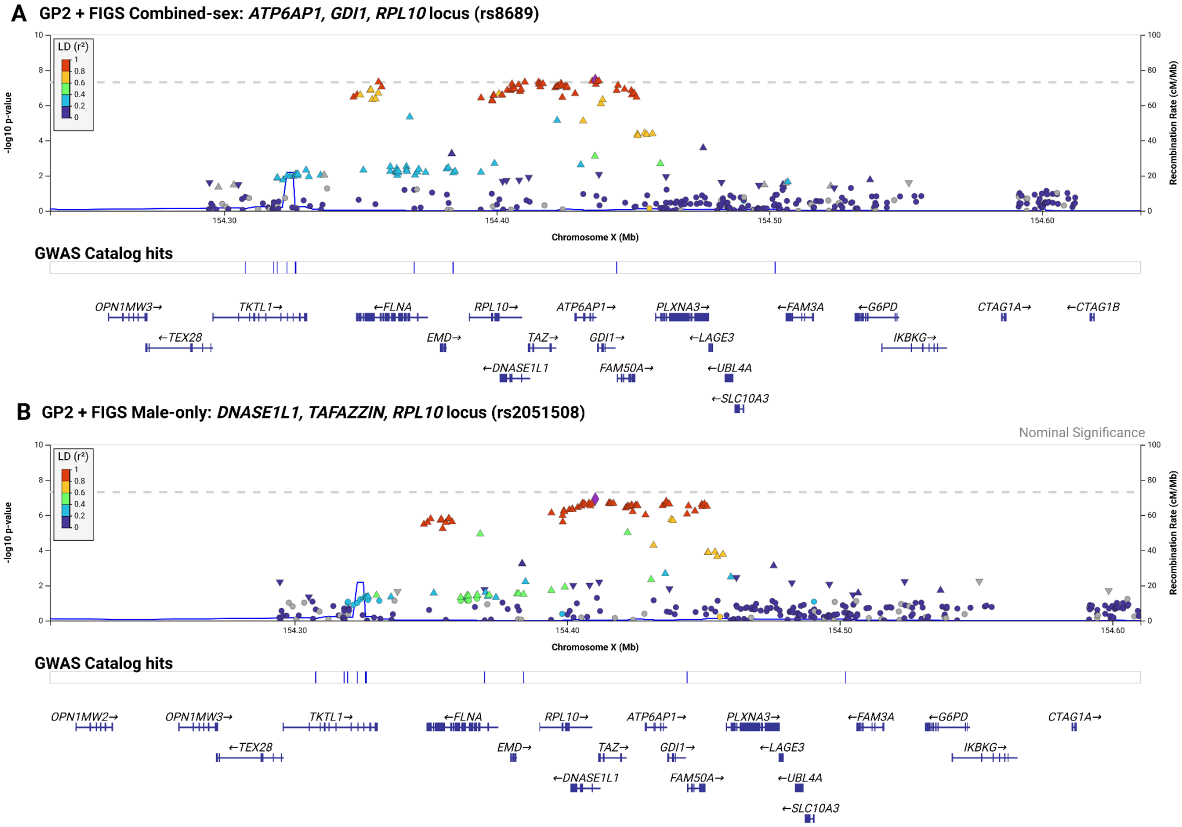


**Supplementary Figure 16. LocusZoom plot of the *RPL10* locus (rs8689, rs2051508)** | Local architecture of the *RPL10* gene-dense region at the lead variant from A: GP2 & FIGS combined-sex meta-analysis across EUR and AJ ancestries, B: GP2 & FIGS male-only meta-analysis across EUR and AJ ancestries. The lead variants in this region differ for each analysis and only the combined-sex analysis reached genome-wide significance $P < 5x10^{-8}$.

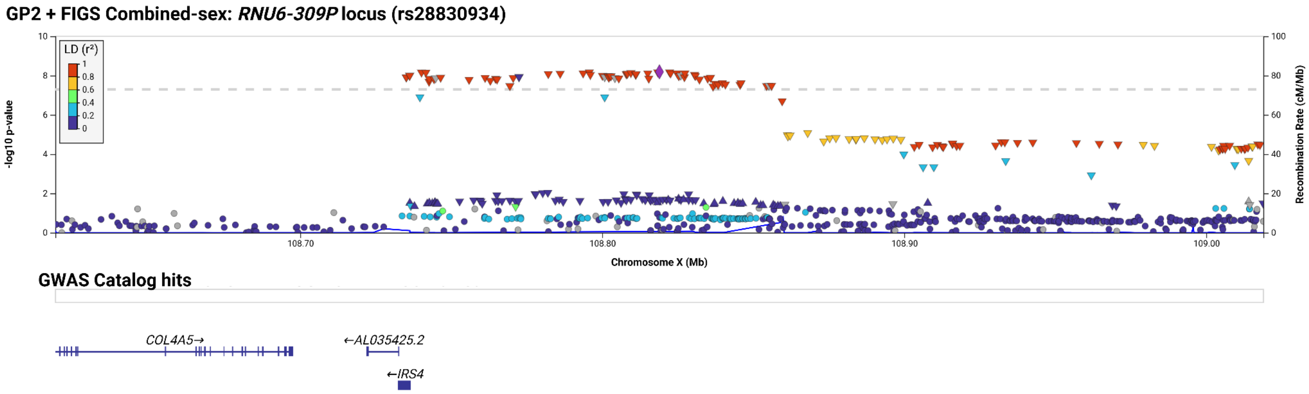


**Supplementary Figure 17. LocusZoom plot of the *RNU6-309P* locus (rs28830934)** | Local architecture of the *RNU6-309P* lead variant from the combined-sex GP2 & FIGS meta-analysis across EUR and AJ ancestries.

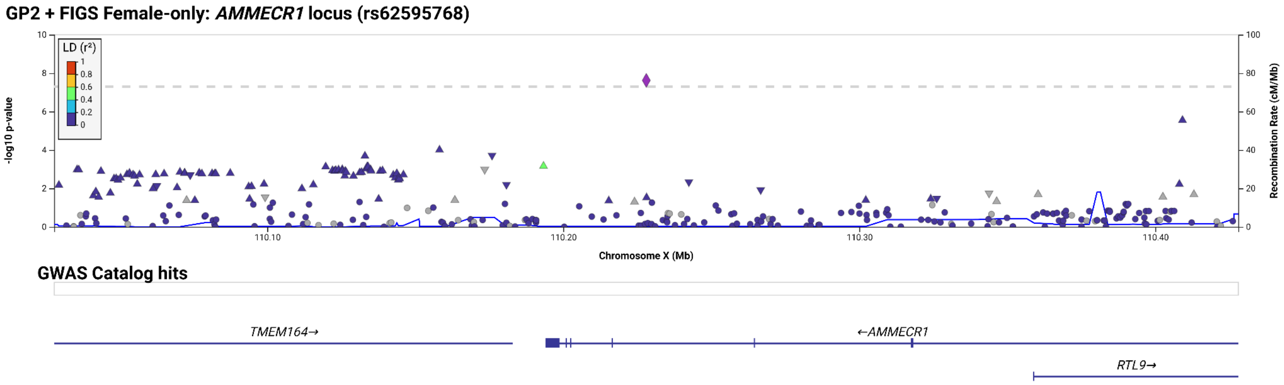


**Supplementary Figure 18. LocusZoom plot of the *AMMECR1* locus (rs62595768)** | Local architecture of the *AMMECR1* lead variant from the female-only GP2 & FIGS meta-analysis across EUR and AJ ancestries.

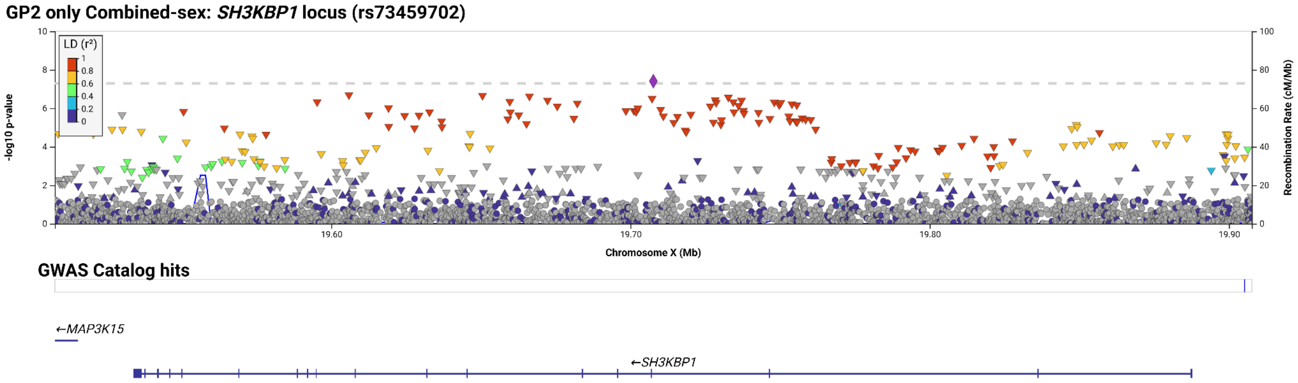


**Supplementary Figure 19. LocusZoom and forest plot of the *SH3KBP1* locus (rs73459702)** | Local architecture of the *SH3KBP1* lead variant from the combined-sex GP2-only meta-analysis across EUR and AJ ancestries.

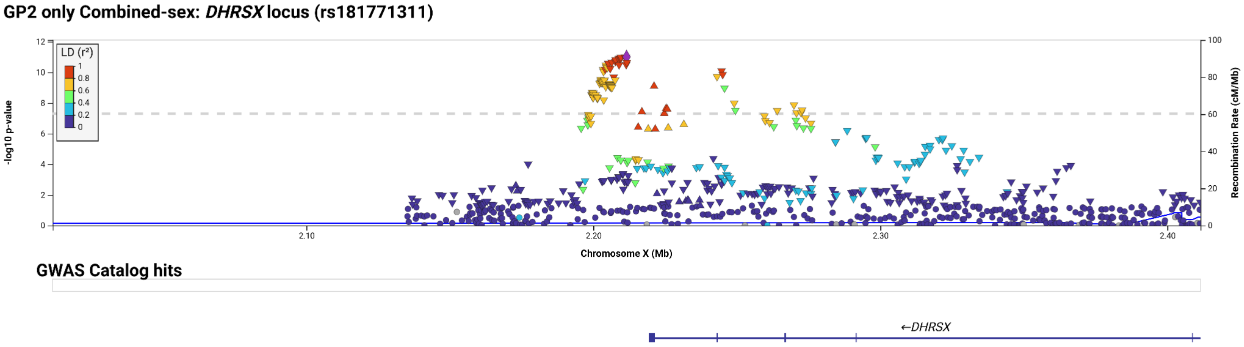


**Supplementary Figure 20. LocusZoom plot of the *DHRSX* locus (rs181771311)** | Local architecture of the *DHRSX* lead variant from the combined-sex GP2-only meta-analysis across EUR and AJ ancestries.

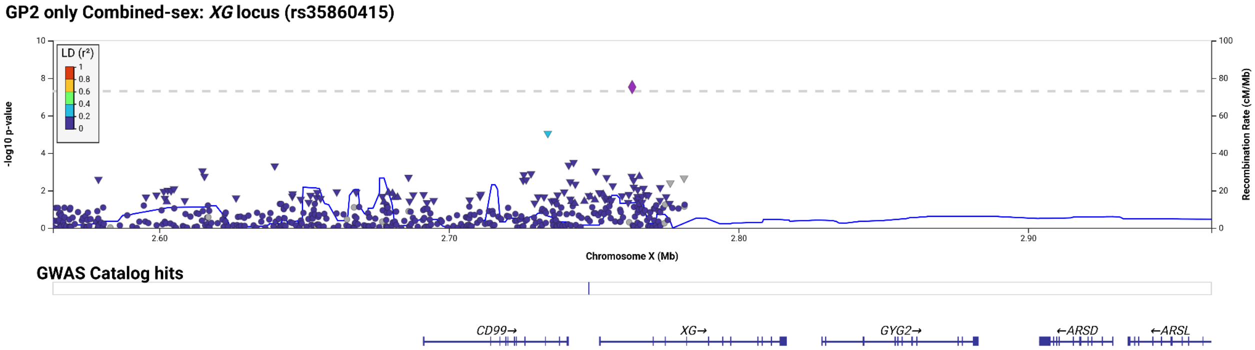


**Supplementary Figure 21. LocusZoom plot of the *XG* locus (rs35860415)** | Local architecture of the *XG* lead variant from the combined-sex GP2-only meta-analysis across EUR and AJ ancestries.

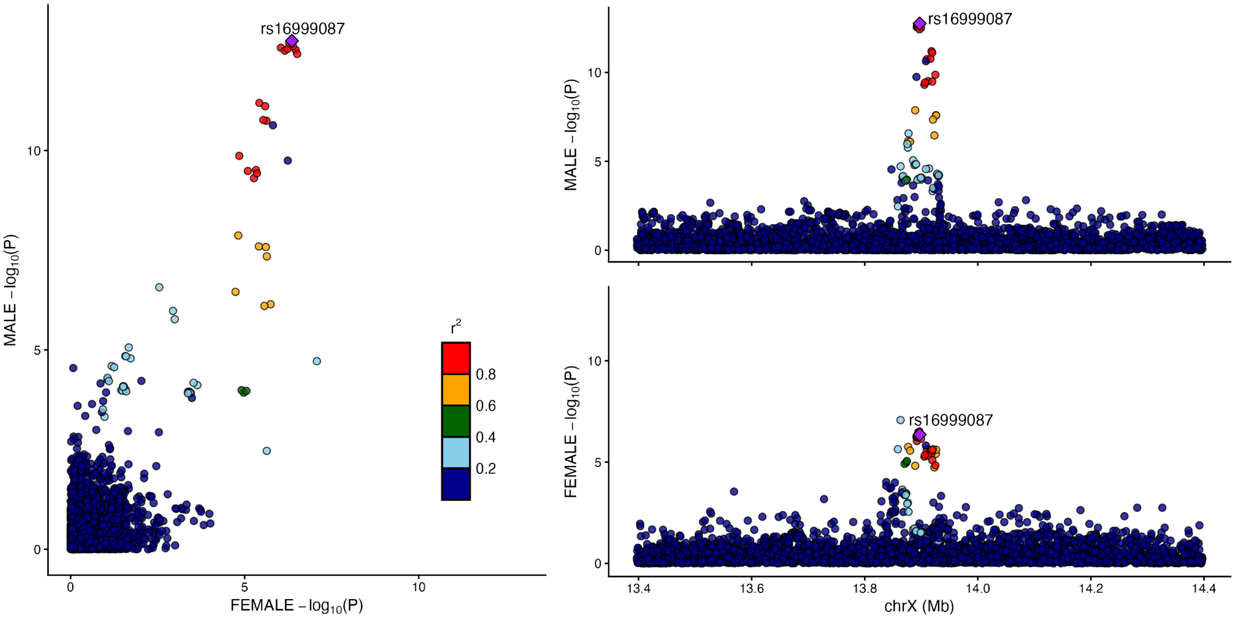


**Supplementary Figure 22. LocusCompare plot of the *GPM6B* locus (rs16999087)** | Summary statistics are compared between male-only and female-only results from the GP2 & FIGS EUR and AJ meta-analyses.

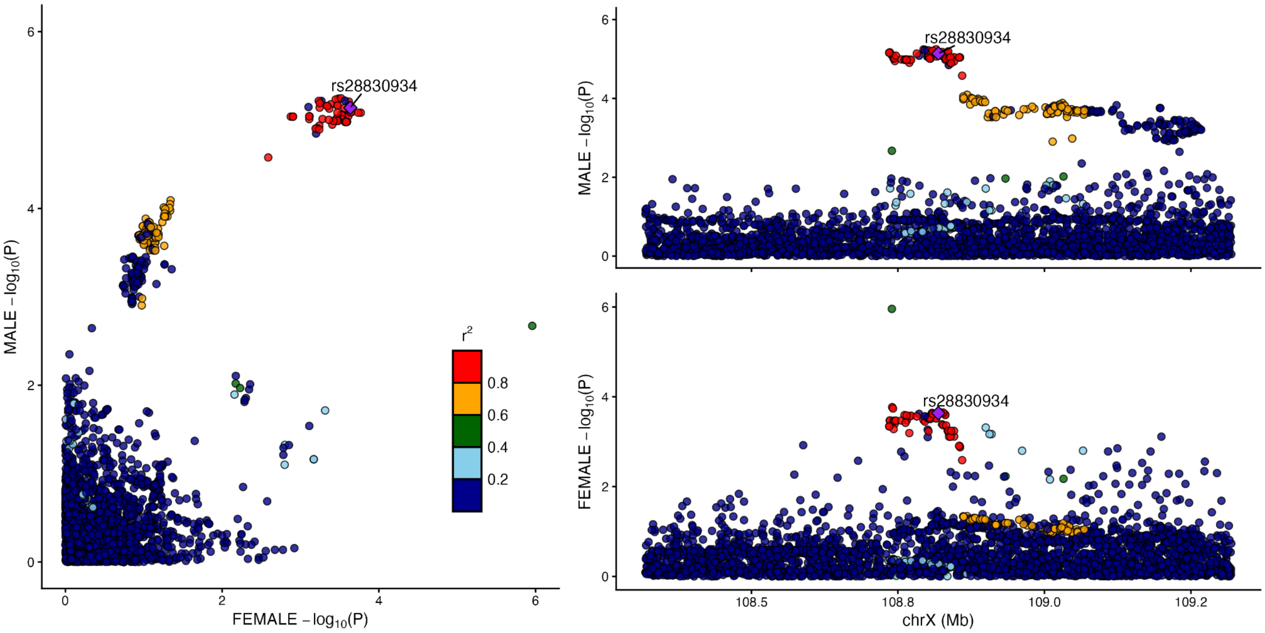


**Supplementary Figure 23. LocusCompare plot of the *RNU6-309P* locus (rs28830934)** | Summary statistics are compared between male-only and female-only results from the GP2 & FIGS EUR and AJ meta-analyses.

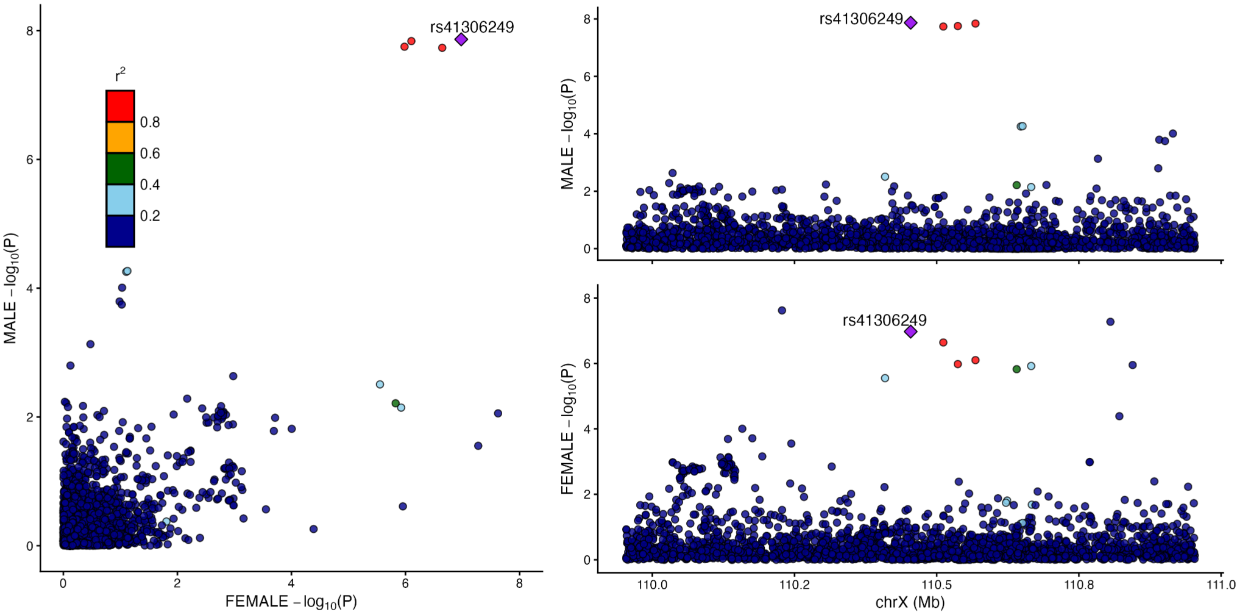


**Supplementary Figure 24. LocusCompare plot of the *RTL9* locus (rs41306249)** | Summary statistics are compared between male-only and female-only results from the GP2 & FIGS EUR and AJ meta-analyses.

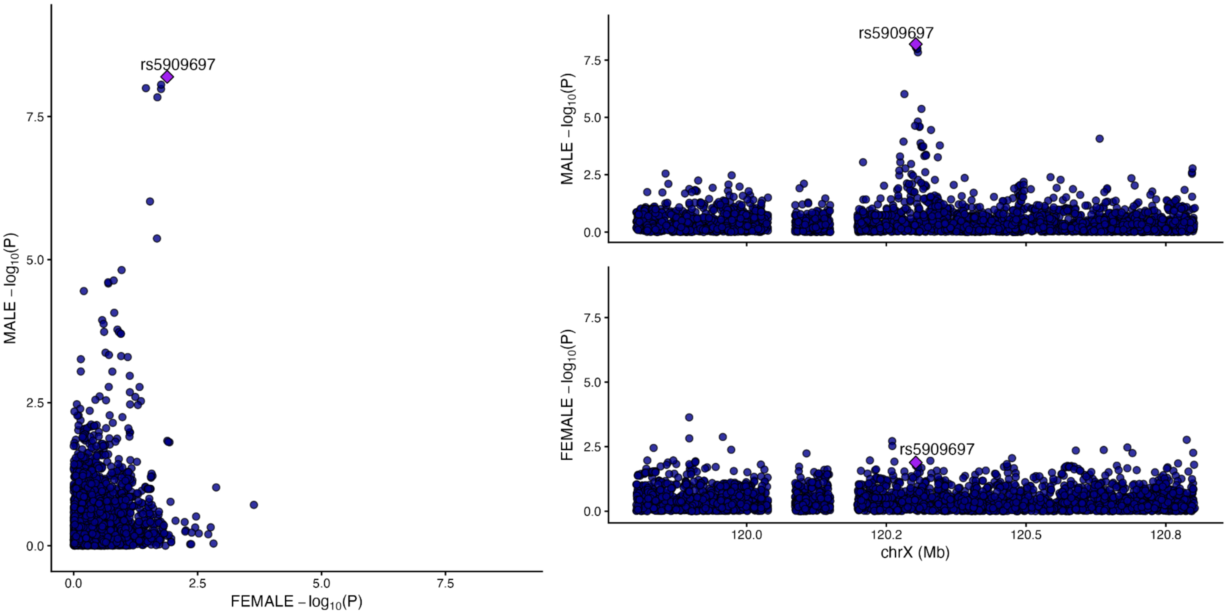


**Supplementary Figure 25. LocusCompare plot of the *TMEM255A* locus (rs5909697)** | Summary statistics are compared between male-only and female-only results from the GP2 & FIGS EUR and AJ meta-analyses.

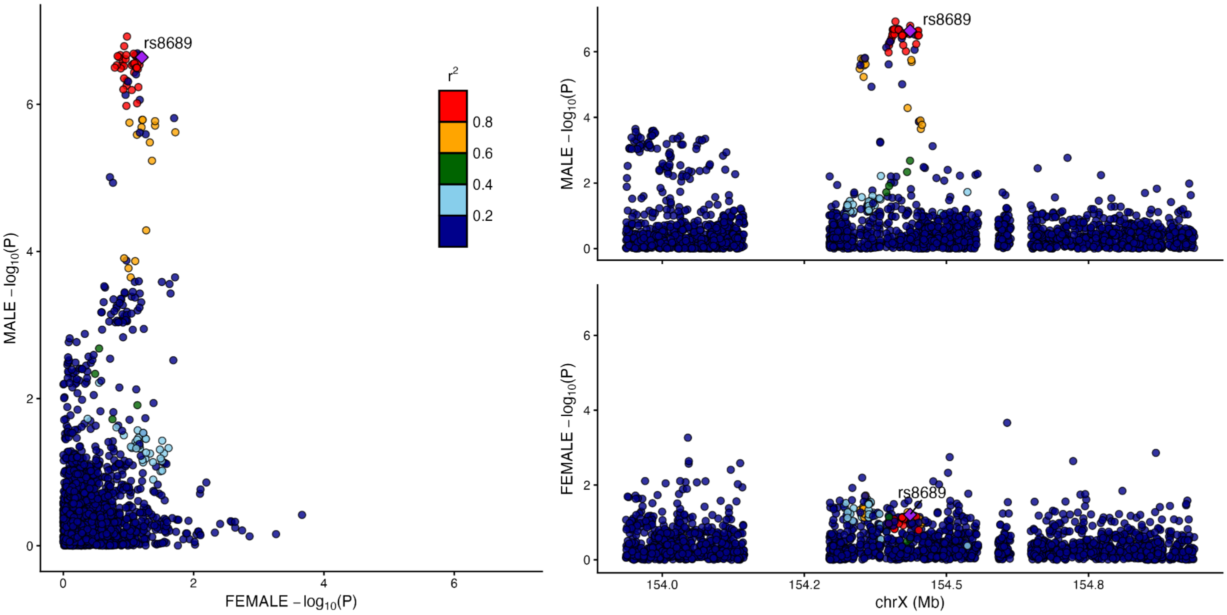


**Supplementary Figure 26. LocusCompare plot of the *ATP6AP1, GDI1, RPL10* locus (rs8689)** | Summary statistics are compared between male-only and female-only results from the GP2 & FIGS EUR and AJ meta-analyses.

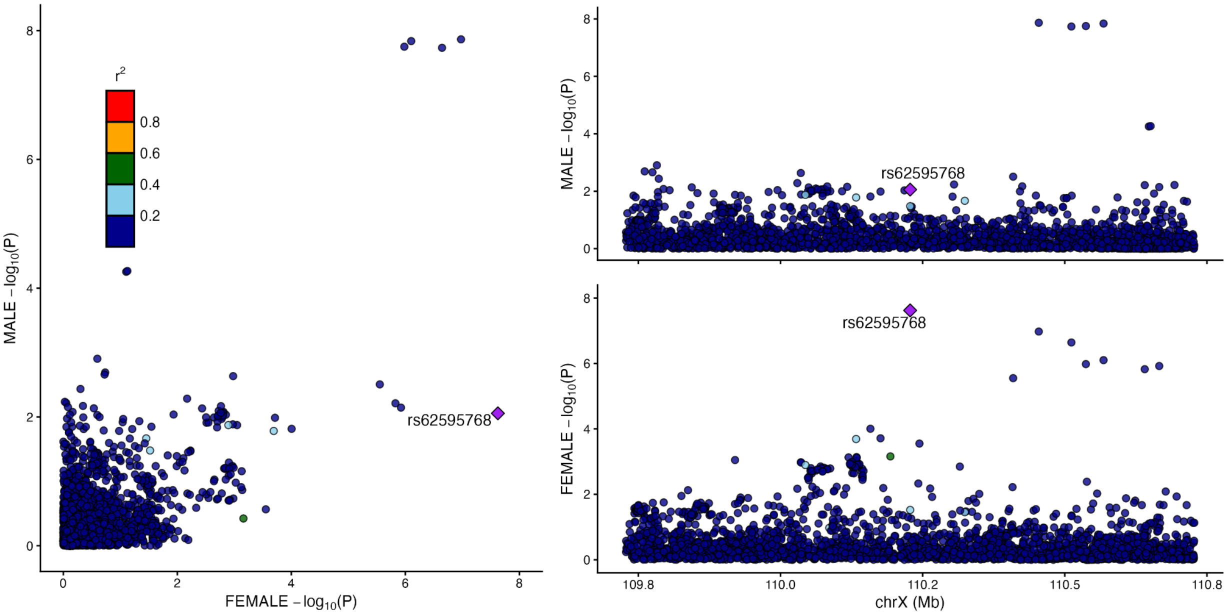


**Supplementary Figure 27. LocusCompare plot of the *AMMECR1* locus (rs62595768)** | Summary statistics are compared between male-only and female-only results from the GP2 & FIGS EUR and AJ meta-analyses.

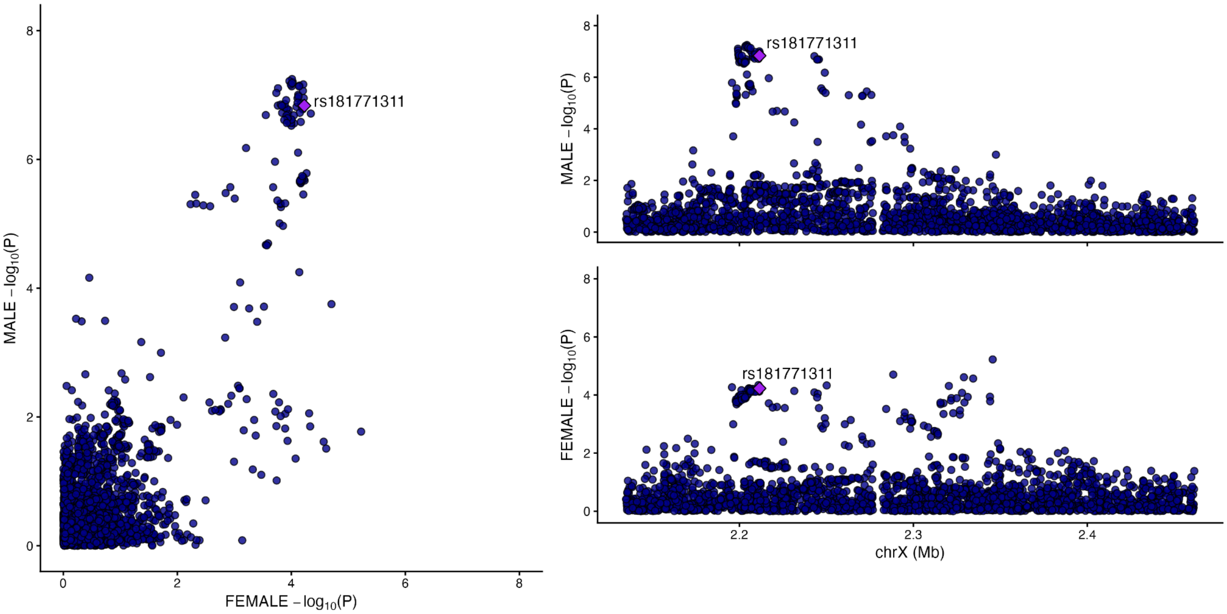


**Supplementary Figure 28. LocusCompare plot of the *DHRSX* locus (rs181771311)** | Summary statistics are compared between male-only and female-only results from the GP2-only EUR and AJ meta-analyses.

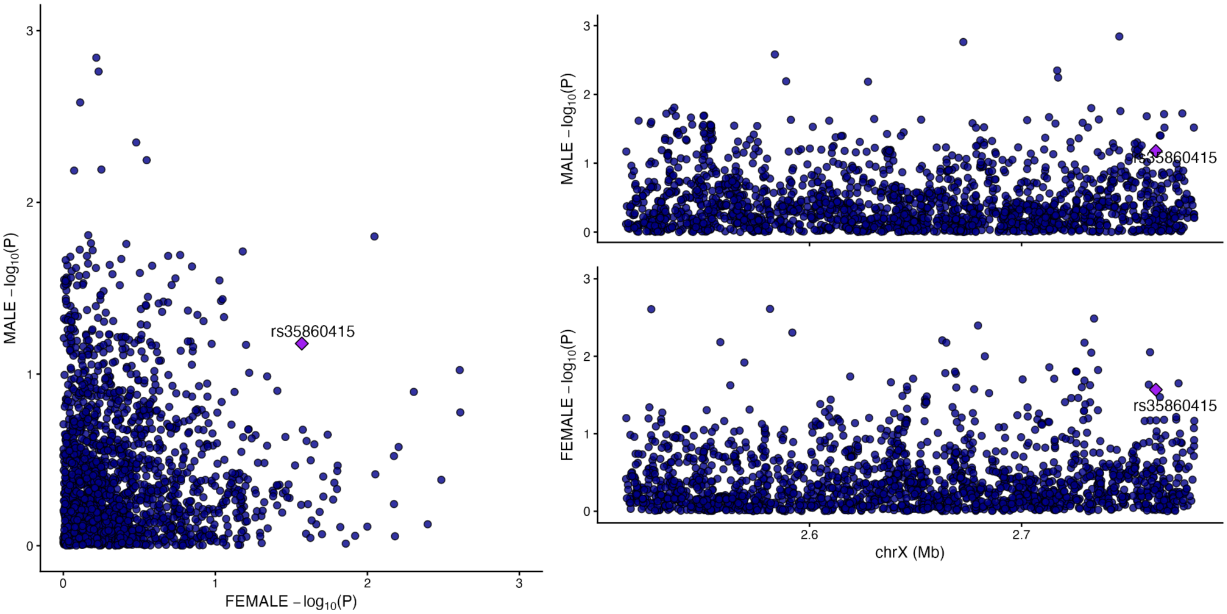


**Supplementary Figure 29. LocusCompare plot of the *XG* locus (rs35860415)** | Summary statistics are compared between male-only and female-only results from the GP2-only EUR and AJ meta-analyses.

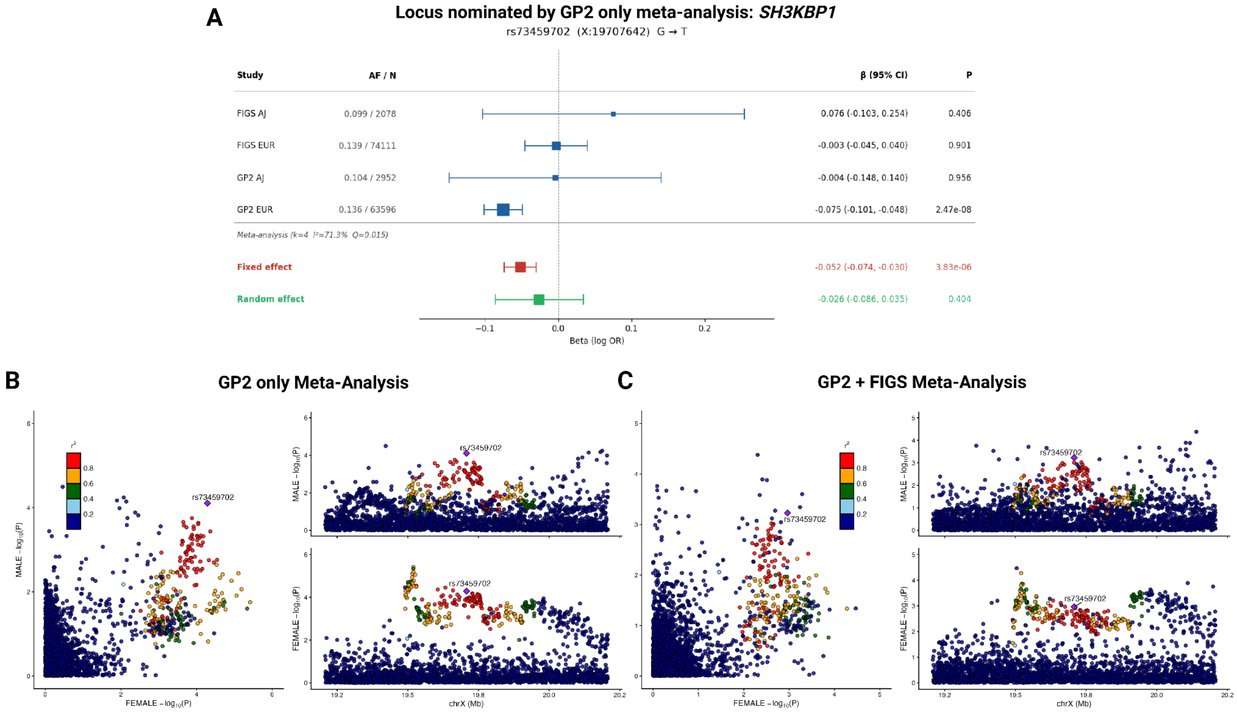


**Supplementary Figure 30. LocusCompare and forest plot of the *SH3KBP1* locus (rs73459702)** | A. Effect estimates across the GP2 & FIGS EUR and AJ meta-analyses for the *SH3KBP1* locus nominated by the GP2-only meta analysis. B. Summary statistics are compared between male-only and female-only results from the GP2-only EUR and AJ meta-analyses. C. Summary statistics are compared between male-only and female-only results from the GP2 & FIGS EUR and AJ meta-analyses.

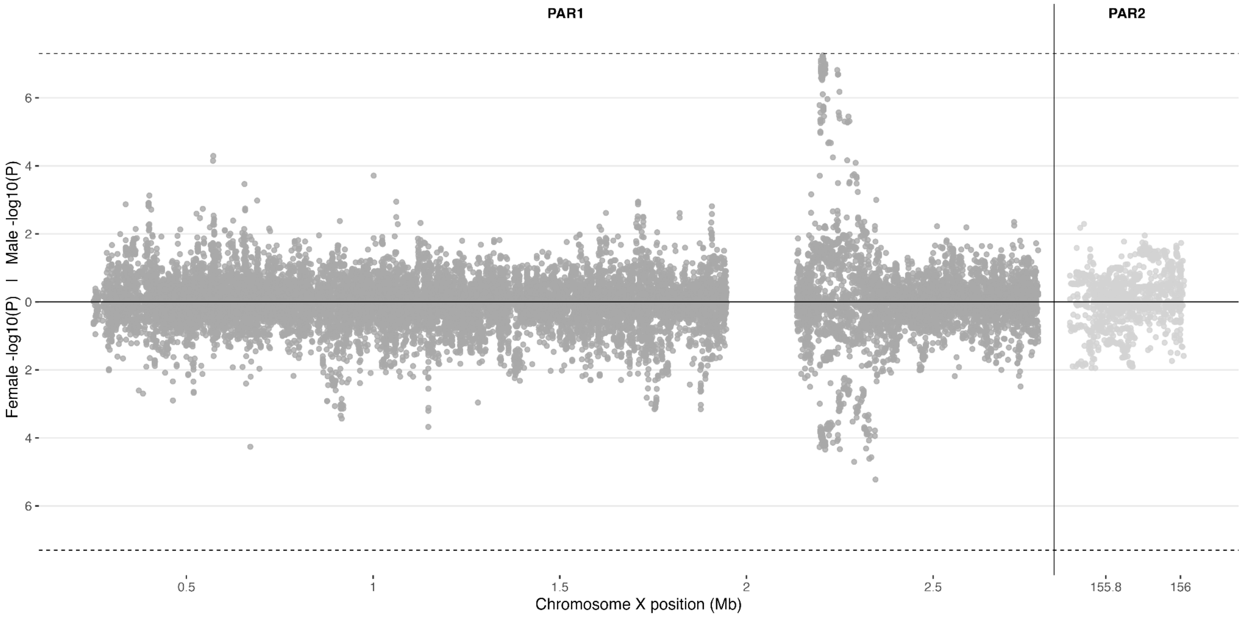


**Supplementary Figure 31. PAR Region Miami Plot for GP2-only EUR & AJ Ancestries** | No PAR1 or PAR2 variants pass the significance level of $P < 5x10^{-8}$ in either sex-stratified analysis.
